# Mapping Mystical-Type Psychedelic Experiences Across Female Reproductive Contexts and Menstrual Cycle Phases

**DOI:** 10.64898/2026.12.17.26370729

**Authors:** Zahira Z. Cohen, Aline Frick, Beatrice Dal Bianco, Hattie Lockwood, Ingeborg Monsen, Lana Porter, Grace Blest-Hopley

## Abstract

Mystical-type experiences may contribute to psychedelics’ therapeutic effects, but their relationship with reproductive context in women remains poorly studied. In a retrospective cross-sectional online survey, 178 participants assigned female at birth rated their most recent psychedelic experience using the Mystical Experience Questionnaire (MEQ-30). Within-group dispersion and exploratory mean scores were compared across naturally cycling participants with regular cycles (NC R; n = 86), hormonal contraceptive users (HC; n = 16), perimenopausal (n = 34) and postmenopausal participants (n = 17); NC participants with irregular cycles (n = 25) were examined separately. In NC R participants, cycle phase was estimated from self-reported timing using broad two-phase, restricted four-window, and exhaustive five-phase coding. Time and space transcendence variability differed across groups and was greater in NC R than postmenopausal participants (variance ratio [*VR*] = 2.53, 95% CI [1.33, 4.31], *p*BH = .003). NC R participants also showed higher variability than HC users in positive mood and time and space transcendence (*VR*s = 4.11 and 1.59, respectively; both *p*BH = .0501), and lower mean positive mood (*p*BH = .017). Neither the NC R–perimenopausal nor the HC–postmenopausal comparison was significant. No phase comparison survived correction. Descriptive dispersion effect sizes were larger under at least one finer coding scheme for four of five outcomes, although patterns differed between schemes. These findings preliminarily link reproductive context to the variability and intensity of mystical-type psychedelic experiences. Hormonal mechanisms and the value of finer phase coding require prospective investigation with verified endocrine measures.

## Introduction

Research on psychedelic-assisted therapies (PAT) has expanded across mood disorders, trauma-related conditions, and transdiagnostic psychopathology (Kelly et al., 2021; Mitchell & Anderson, 2024). Many of these disorders disproportionately affect women (Olff, 2017; Pavlidi et al., 2022; Saunders et al., 2023), and some women experience hormone-linked symptom exacerbations, including premenstrual worsening across diagnoses (Eisenlohr-Moul., 2025; Kuehner & Nayman, 2021; Peters et al., 2025).

Classic psychedelics alter perception, affect, self-processing, and experiences of time and space, primarily through serotonin 5-HT2A receptor agonism (López-Giménez & González-Maeso, 2017; Nichols, 2016; Vollenweider & Smallridge, 2022). Interindividual variability in response and tolerability limits clinical implementation (Aday et al., 2021; Viljoen et al., 2026). Mystical-type experiences, characterised by feelings of unity, sacredness, transcendence of time and space, deeply felt positive mood, ineffability, and noetic quality, are potential correlates and predictors of treatment outcome (Ko et al., 2022). Their intensity correlates with enduring personal meaning and psychological well-being (Griffiths et al., 2008). Beyond total scores, positive mood is linked to persisting positive effects and symptom reduction (Barrett et al., 2015; 2020; Bostoen et al., 2026; McCulloch et al., 2022), and transcendence of time and space to positive affect in daily life (Sznitman et al., 2025), without establishing causality for clinical benefit. The occurrence and intensity of mystical-type experiences and therapeutic potential of PAT may reflect interacting factors, including dose, substance, set, and setting (Viljoen et al., 2026).

Biomedical research historically favoured male participants and animals, often treating female physiology as a confounder (Moyer et al., 2019; Pawluski et al., 2020; Prakash et al., 2018). Preclinical psychedelic studies identified sex-dependent behavioural and neurobiological effects (Pedicini & Cordner, 2023; Shadani et al., 2024). Despite increasing attention to setting, expectancy, and therapeutic support, psychedelic research and practice insufficiently integrate sex- and hormone-related biological variables (Cohen & Blest-Hopley, 2025; McCulloch et al., 2024; Pronovost-Morgan et al., 2025). Hormonal state remains a plausible, under-characterised influence on variability in psychedelic exposure, response, and tolerability (Kuypers et al., 2026).

Clinical studies rarely document menstrual cycle (MC) phase, hormonal contraceptive (HC) use and type, reproductive stage (including peri-, post-, and surgical menopause), hormone therapy, or endocrine sensitivity (Cohen & Blest-Hopley, 2025; Ekoh et al., 2025). These factors may shape emotional regulation, therapeutic satisfaction, and neuroplasticity, potentially affecting outcomes (Anderlik et al., 2026; Schindler et al., 2018; Srivastava et al., 2013). The absence of hormone-informed frameworks raises efficacy and safety concerns (Cohen & Blest-Hopley, 2025; Ekoh et al., 2025; McCulloch et al., 2024; Soylemez et al., 2025).

Such frameworks must recognise endocrine variability across reproductive stages, distinguishing naturally cycling (NC) from hormonally regulated cycles. NC involves cyclically fluctuating ovarian hormones and neuroactive steroids. Oestradiol (E2) rises during the follicular phase and peaks around ovulation, whereas progesterone (P4) rises predominantly in the luteal phase (Reed & Carr, 2018). Allopregnanolone (ALLO), a neuroactive P4 metabolite, rises luteally and declines in the late luteal and perimenstrual window (Hamidovic et al., 2023). Cycle length and ovulation timing vary between and within individuals (Bull et al., 2019). Persistent deviations define irregular cycles, affecting one in six menstruating individuals, and can reflect disrupted hypothalamic-pituitary-ovarian (HPO) signalling (Heller, Christensen, et al., 2025). Exogenous hormone exposure (via HC) alters HPO signalling and may reduce or suppress endogenous ovarian cyclicity, depending on type, formulation, and regimen (D’Arpe et al., 2016; Teal & Edelman, 2021). Perimenopause involves increasing cycle irregularity, anovulation, and unpredictable hormone fluctuations (Santoro, 2016; Santoro et al., 2021). Postmenopause involves absent ovarian cyclicity, relatively stable low E2 and P4, and elevated gonadotropins (Motlani et al., 2023).

Hormonal effects extend beyond reproductive physiology. E2 and P4 modulate serotonergic, dopaminergic, glutamatergic, and GABAergic signalling relevant to affective regulation, salience attribution, cognitive flexibility, interoception, and sensory integration (Bethea et al., 2002; Cohen & Blest-Hopley, 2025). They regulate synaptic plasticity (Jacobs & D’Esposito, 2011; Srivastava et al., 2013), overlapping with psychedelic mechanisms, including 5-HT2A signalling, brain-derived neurotrophic factor (BDNF), TrkB, and structural plasticity (Ly et al., 2018; Shao et al., 2021). In postmenopausal women, oestrogen treatment (Kugaya et al., 2003) and combined E2 and P4 (Moses et al., 2000) increased cortical 5-HT2A receptor binding potential, whereas platelet binding varied with cycle week and contraceptive use, but not age (Spigset & Mjörndal, 1997), and across ovulation-confirmed cycles (Wihlbäck et al., 2004), in no clear direction. ALLO positively modulates GABA-A receptors, influencing inhibitory tone and stress sensitivity, particularly premenstrually (Amin et al., 2006; Gilfarb & Leuner, 2022; Guennoun, 2020). Preclinical evidence suggests oestrus phase influences behavioural responses to psilocybin, LSD, and psilocin, including greater psilocybin-induced head twitch responses (a 5-HT2A proxy) during low-oestradiol diestrus (Zylko et al., 2025; Marecki et al., 2026). Direct human evidence remains limited (Kothiwala et al., 2026; Kuypers et al., 2026).

Reproductive context may influence psychological and bodily states during psychedelic experiences, beyond pharmacological sensitivity. Neuroimaging studies associate cycle fluctuations with structural and connectivity changes (Avila-Varela et al., 2024; Heller, Güllmar, et al., 2025; Pritschet et al., 2020), and menopausal stages with differences in brain structure, connectivity, and energy metabolism (Brinton et al., 2015; Mosconi et al., 2021). Cycle-related hormonal changes may coincide with phase-dependent emotional and somatic symptoms (“windows of vulnerability” in Figure 1; Lambert et al., 2026; Nolan & Hughes, 2022; Rosen Vollmar et al., 2025). Premenstrual or perimenstrual exacerbations reported across affective and anxiety-related disorders suggest the menstrual cycle’s transdiagnostic role (Eisenlohr-Moul, 2025; Handy et al., 2022; Marwick et al., 2025; Peters et al., 2025). Pre-drug well-being, emotional excitability, and anxiety may predict LSD response (Vizeli et al., 2024). Associations between hormone levels and well-being may depend on cycle phase (Doornweerd & Gerritsen, 2025). Thus, cycle-related changes in pre-drug affect, part of the psychological “set”, may relate to subjective psychedelic effects.

**Figure 1.**
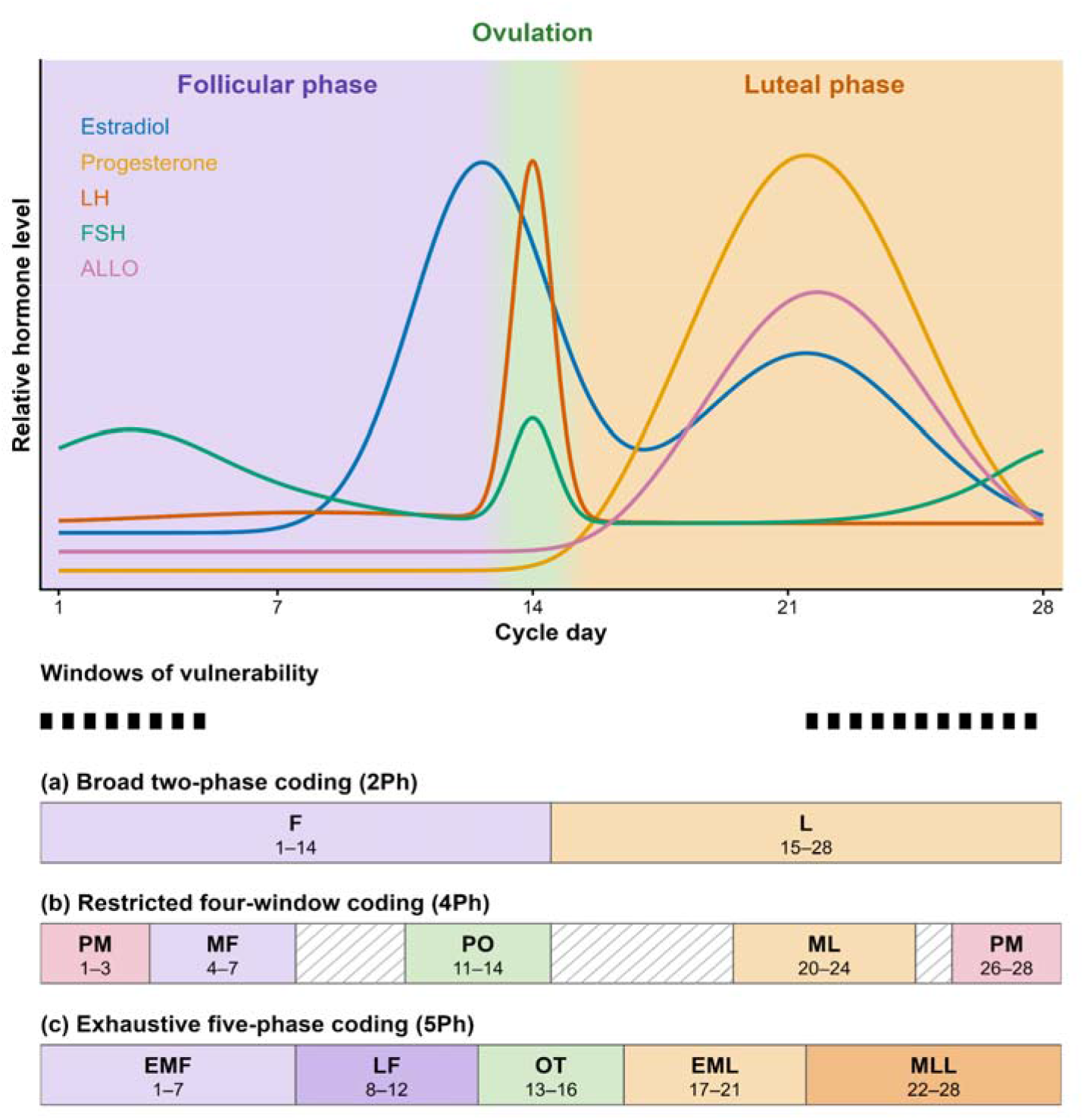
Illustration of Ovarian and Pituitary Hormone Fluctuations Across the MC and the Three Phase-Coding Schemes. Note. Hormone curves and vulnerability windows (days 22–28 and 1–5) are illustrative. The standardised 28-day cycle assumes a 14-day luteal phase. Hatching marks represent unassigned days. LH = luteinising hormone, FSH = follicle-stimulating hormone, ALLO = allopregnanolone. (a) **Broad two-phase (2Ph) coding scheme:** F = follicular, L = luteal. (b) **Restricted four-window (4Ph) coding scheme:** PM = perimenstrual, MF = mid-follicular, PO = periovulatory, ML = mid-luteal. (c) **Exhaustive five-phase (5Ph) coding scheme:** EMF = early-to-mid follicular, LF = late follicular/pre-ovulatory, OT = ovulatory transition, EML = early-to-mid luteal, MLL = mid-to-late luteal. Hormone timing based on Häggström (2014) and Stricker et al. (2006); Generated in R with AI-assisted code (Claude Opus 5.5, Anthropic).

Beyond reducing endogenous cyclicity, HC introduces distinct exogenous hormone effects (D’Arpe et al., 2016). Natural cycling and oral contraceptive use are both associated with differences in functional connectivity, including networks implicated in affective and cognitive processing (Hidalgo-Lopez et al., 2020; Hidalgo-Lopez et al., 2023; Petersen et al., 2014; Casto et al., 2022). Preliminary evidence suggests that synthetic hormones may influence 5-HT2A receptor binding (Kauffmann et al., 2025, preprint; Spigset & Mjörndal, 1997) and responses to psychological interventions involving fear extinction (Graham, 2022). HC use may therefore be relevant to the intensity and variability of psychedelic experiences (Kuypers et al., 2026).

Perimenopause combines unpredictable ovarian hormone fluctuations with changes in sleep, mood, cognition, and somatic symptoms that may influence psychedelic experiences (Santoro, 2016; Gava et al., 2019; Maki & Henderson, 2016). Variability may exceed that in hormonally stable, low-hormone postmenopause, although age and life context differ. Irregular cycles (IR) in reproductive-age NC individuals offer another comparison, although their endocrine causes may differ substantially from those of perimenopause (Heller, Christensen, et al., 2025). Comparing NC IR participants with regularly-cycling NC and perimenopausal participants may dissociate effects due to reproductive unpredictability from those due to life stage.

If mystical-type experiences relate to therapeutic benefit, omitting reproductive context and MC phase may obscure meaningful variability in acute psychedelic experience, tolerability, and treatment outcome (Cohen & Blest-Hopley, 2025). In a pooled analysis of controlled trials, Mason et al. (2026, preprint) noted that MC phase had not been assessed, precluding examination of its contribution to unexplained variability in female participants’ acute subjective responses.

### The present study

We examine self-reported reproductive status and MC phase as potential sources of variability in mystical-type psychedelic experiences using retrospective data from the online Survey of Female Psychedelic Use (Lockwood et al., 2026; in preparation). This hypothesis-generating study informs prospective studies with objective verification of MC phase.

The initial comparison includes four reproductive groups: naturally cycling with regular cycles (NC R), HC users, perimenopausal, and postmenopausal. An exploratory analysis compares NC IR with NC R and perimenopausal groups. Our primary question is whether within-group variability in MEQ-30 scores differs across reproductive groups presumed to differ in hormonal stability. NC R responses, spanning all cycle phases, are expected to vary more than those of the HC and postmenopausal groups, which presumably have reduced or absent endogenous ovarian cyclicity. Perimenopausal responses are also expected to vary more than those of both groups, given unpredictable endocrine fluctuations. HC users and postmenopausal participants share presumed hormonal stability but differ in age, life stage, and exogenous hormone exposure; this comparison, like that of NC R and perimenopausal groups, is non-directional. The NC IR group, with potentially heterogeneous endocrine patterns, resembles the perimenopausal group in hormonal unpredictability and the NC R group in age and life stage; its variability is therefore compared non-directionally with both.

Our secondary question is whether MEQ-30 responses in the NC R group differ by estimated cycle phase at the time of psychedelic use and by phase-coding resolution. We examine three schemes: broad two-phase coding, restricted four-window coding (intervening days unassigned, yielding more hormonally distinct windows), and exhaustive five-phase coding (every cycle day assigned, so some phases span hormonal transitions). Finer phase coding should yield larger effect sizes for mean and dispersion differences by distinguishing periods combined in broader categorisations (See Figure 1). Given shared cycle-day data, sensitivity to phase definition is assessed descriptively. Mean differences are exploratory, without directional predictions.

## Results and Discussion

### Reproductive Groups (Question 1)

Descriptive statistics appear in Table 1, group variances in Figure 2, and score distributions in Figure S1.

**Figure 2.**
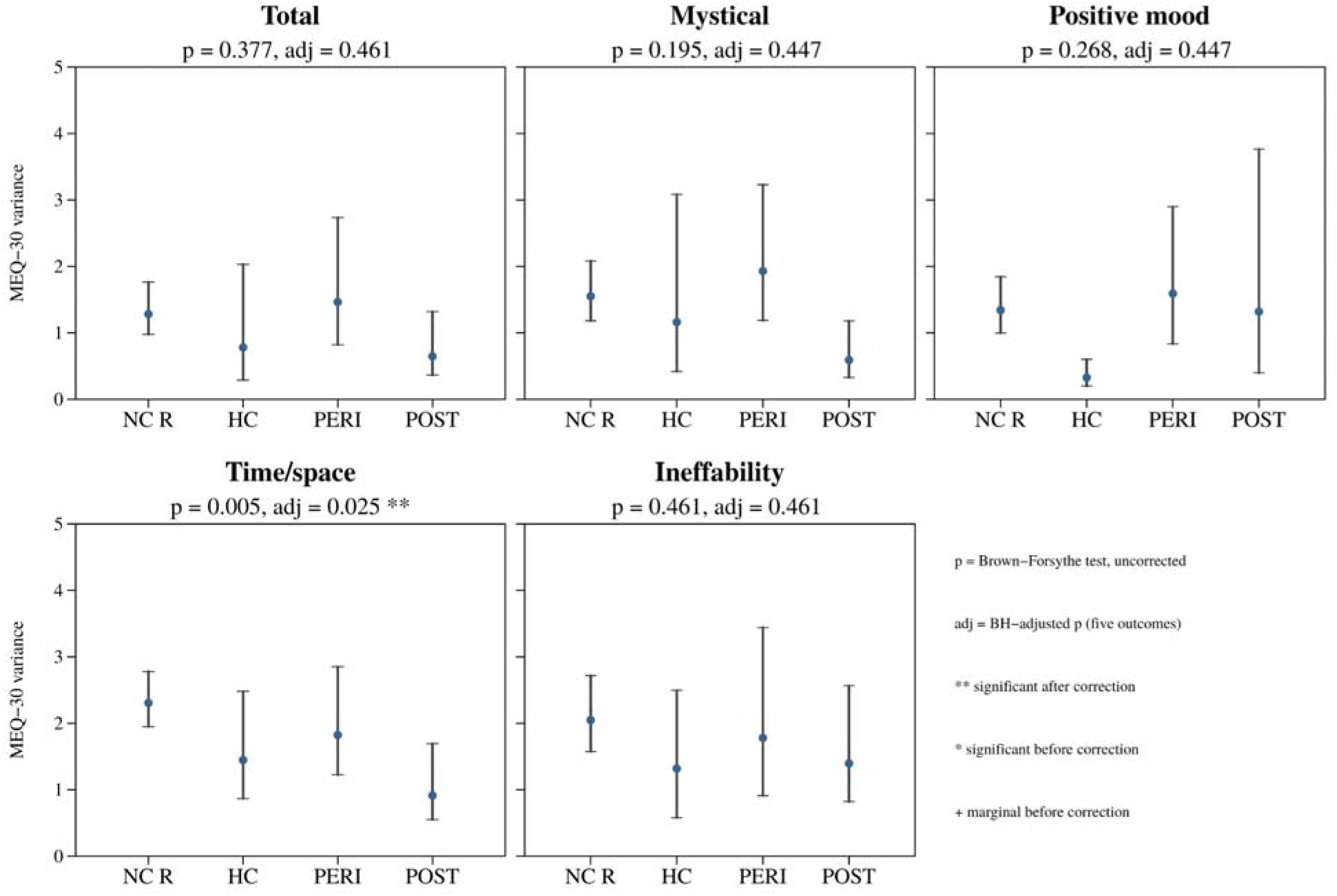
Within-Group Variance of MEQ-30 Outcomes by Reproductive Group. *Note. Points show group variances and error bars show 95% BCa bootstrap confidence intervals (10,000 resamples, stratified by group). The y-axis is shared across panels and runs from 0 to 5. MEQ-30 = Mystical Experience Questionnaire-30 (scores range from 0 to 5); NC R = naturally cycling participants with regular cycles; HC = hormonal contraceptive users; PERI = perimenopausal participants; POST = postmenopausal participants. Mystical = Mysticality; Time/Space = Transcendence of time and space*.

**Table 1.** Descriptive Statistics for MEQ-30 Outcomes by Reproductive Group.

| Outcome / Group | n | M | SD | Variance | Mdn |
|---|---|---|---|---|---|
| MEQ-30 total |  |  |  |  |  |
| NC R | 86 | 3.30 | 1.13 | 1.28 | 3.48 |
| NC IR | 25 | 3.40 | 1.34 | 1.80 | 3.83 |
| HC | 16 | 3.62 | 0.88 | 0.78 | 3.78 |
| Perimenopausal | 34 | 3.48 | 1.21 | 1.46 | 3.73 |
| Postmenopausal | 16 | 3.73 | 0.80 | 0.65 | 3.80 |
| Mysticality |  |  |  |  |  |
| NC R | 86 | 3.34 | 1.25 | 1.55 | 3.53 |
| NC IR | 25 | 3.53 | 1.41 | 1.99 | 4.07 |
| HC | 16 | 3.49 | 1.08 | 1.16 | 3.70 |
| Perimenopausal | 34 | 3.45 | 1.39 | 1.93 | 3.77 |
| Postmenopausal | 16 | 3.74 | 0.77 | 0.59 | 3.93 |
| Positive mood |  |  |  |  |  |
| NC R | 86 | 3.54 | 1.16 | 1.34 | 3.83 |
| NC IR | 25 | 3.64 | 1.19 | 1.40 | 4.00 |
| HC | 16 | 4.14 | 0.57 | 0.33 | 4.08 |
| Perimenopausal | 34 | 3.67 | 1.26 | 1.59 | 4.08 |
| Postmenopausal | 17 | 3.88 | 1.15 | 1.32 | 4.17 |
| Transcendence of time and space |  |  |  |  |  |
| NC R | 86 | 2.83 | 1.52 | 2.31 | 2.92 |
| NC IR | 25 | 2.77 | 1.70 | 2.89 | 3.17 |
| HC | 16 | 3.28 | 1.20 | 1.45 | 3.33 |
| Perimenopausal | 34 | 3.21 | 1.35 | 1.82 | 3.25 |
| Postmenopausal | 16 | 3.51 | 0.96 | 0.91 | 3.50 |
| Ineffability |  |  |  |  |  |
| NC R | 86 | 3.56 | 1.43 | 2.05 | 4.00 |
| NC IR | 25 | 3.57 | 1.74 | 3.03 | 4.33 |
| HC | 16 | 3.83 | 1.15 | 1.32 | 4.00 |
| Perimenopausal | 34 | 3.81 | 1.33 | 1.78 | 4.00 |
| Postmenopausal | 17 | 3.92 | 1.18 | 1.40 | 4.33 |

*Note.* MEQ-30 = Mystical Experience Questionnaire-30 (scores range from 0 to 5); NC R = naturally cycling participants with regular cycles; NC IR = naturally cycling participants with irregular cycles; HC = hormonal contraceptive users. Group sizes differ across outcomes because of missing subscale data. Variance is the within-group variance, the primary outcome of the group comparisons.

#### Omnibus test

Nondirectional Brown–Forsythe tests showed that within-group variability differed across the four reproductive groups for transcendence of time and space (hereafter, transcendence), *F*(3, 148) = 4.46, *p* = .005, *p*_BH_ = .025, ω² = .064. Differences were nonsignificant for the total score (*F*(3, 148) = 1.04, *p* = .377), mysticality (*F*(3, 148) = 1.59, *p* = .195), positive mood (*F*(3, 149) = 1.33, *p* = .268), and ineffability (*F* < 1). See Figure 2.

#### Planned contrasts

Four of six contrasts used one-sided Brown–Forsythe tests. As predicted, all five variance ratios (VRs) indicated greater variability in NC R participants than in HC users. Variance differences for positive mood (VR = 4.11, 95% CI [1.88, 7.37], *F*(1, 100) = 4.64, *p* = .017) and transcendence (VR = 1.59 [0.87, 2.80], *F*(1, 100) = 4.33, *p* = .020) were significant before correction and marginal afterward (both *p*_BH_ = .0501). The positive mood CI excluded 1. The total score difference was marginal only before correction (VR = 1.64 [0.53, 4.53], *F*(1, 100) = 1.99, *p* = .081, *p*_BH_ = .126). Differences were nonsignificant for mysticality (VR = 1.34 [0.45, 3.94], *F*(1, 100) = 1.33, *p* = .126, *p*_BH_ = .126) and ineffability (VR = 1.55 [0.73, 3.56], *F*(1, 100) = 1.41, *p* = .119, *p*_BH_ = .126).

As predicted, NC R participants were more variable than postmenopausal participants in transcendence, VR = 2.53 [1.33, 4.31], *F*(1, 100) = 10.84, *p* < .001, *p*_BH_ = .003. Greater NC R variability in mysticality was significant before correction and marginal afterward (VR = 2.63 [1.18, 4.97], *F*(1, 100) = 3.22, *p* = .038, *p*_BH_ = .095). The total score difference was marginal only before correction (VR = 1.98 [0.85, 3.72], *F*(1, 100) = 1.81, *p* = .091, *p*_BH_ = .151). Positive mood (VR = 1.02 [0.31, 3.55]) and ineffability (VR = 1.47 [0.69, 2.69]) did not differ significantly (both *F*s < 1).

Perimenopausal participants showed greater positive mood variability than HC users, a marginal difference only before correction (VR = 4.87 [1.68, 10.95], *F*(1, 48) = 2.60, *p* = .057, *p*_BH_ = .267). Variability did not differ significantly for the total score (VR = 1.88 [0.40, 5.81], *F*(1, 48) = 1.01, *p* = .160) or mysticality (VR = 1.66 [0.42, 5.24], *F*(1, 48) = 1.49, *p* = .114). Tests for transcendence (VR = 1.26 [0.57, 2.54]) and ineffability (VR = 1.35 [0.43, 3.92]) were nonsignificant (both *F*s < 1).

Before correction, perimenopausal participants showed significantly greater variability than postmenopausal participants in mysticality (VR = 3.27 [1.19, 7.05], *F*(1, 48) = 3.27, *p* = .038, *p*_BH_ = .181) and marginally greater variability in transcendence (VR = 2.00 [0.90, 3.96], *F*(1, 48) = 2.20, *p* = .072, *p*_BH_ = .181). Neither difference survived correction. Differences were nonsignificant for the total score (VR = 2.27 [0.73, 5.19]), positive mood (VR = 1.21 [0.18, 4.49]), and ineffability (VR = 1.27 [0.43, 3.10]), all *F*s < 1.

All 20 directional tests (four contrasts × five outcomes) yielded VR > 1, as predicted. With shared participants and correlated outcomes, this directional agreement is descriptive.

Two-sided Brown–Forsythe tests comparing postmenopausal participants and HC users were nonsignificant for every outcome. VRs (postmenopausal/HC) were 0.83 [0.19, 2.74] for the total score, 0.51 [0.11, 1.77] for mysticality, 0.63 [0.27, 1.48] for transcendence, and 1.06 [0.36, 3.07] for ineffability (all *F*s < 1). For positive mood, VR = 4.04 [1.01, 15.12], *F*(1, 31) = 1.65, *p* = .208, *p*_BH_ = .855. The first four CIs were wide and included 1. The positive mood CI just excluded 1.

NC R and perimenopausal participants did not differ significantly in variability (two-sided Brown–Forsythe tests). VRs were close to 1 (range 0.80 to 1.26), and all CIs included 1. The transcendence difference was marginal only before correction, VR (NC R/perimenopausal) = 1.26, 95% CI [0.78, 2.01], *F*(1, 118) = 3.50, *p* = .064, *p*_BH_ = .319. For ineffability, VR = 1.15 [0.54, 2.38], *F*(1, 118) = 1.30, *p* = .256. The total score (VR = 0.88 [0.42, 1.72]), mysticality (VR = 0.80 [0.42, 1.42]), and positive mood (VR = 0.84 [0.41, 1.77]) yielded *F*s < 1.

In exploratory two-sided tests comparing NC IR and perimenopausal participants, the total score (VR = 1.23, 95% CI [0.46, 2.81]), mysticality (VR = 1.03 [0.39, 2.36]), and positive mood (VR = 0.88 [0.36, 2.15]) yielded nonsignificant results (*F*s < 1). Variance differences were also nonsignificant for transcendence (VR = 1.59 [0.84, 2.81], *F*(1, 57) = 2.04, *p* = .159, *p*_BH_ = .460) and ineffability (VR = 1.70 [0.60, 4.12], *F*(1, 57) = 1.81, *p* = .184, *p*_BH_ = .460). All five CIs were wide and included 1 (Figure S5).

NC IR and NC R participants showed no significant variance differences. VRs were 1.41 [0.72, 2.57] for the total score, 1.28 [0.61, 2.42] for mysticality, 1.05 [0.55, 1.98] for positive mood, 1.26 [0.83, 1.84] for transcendence, and 1.48 [0.75, 2.63] for ineffability (all *F*s < 1). All five VRs exceeded 1, and all CIs included 1 (Figure S6).

#### Mean differences

All mean comparisons were exploratory and nondirectional (Figure S1). The omnibus Welch’s ANOVA for positive mood was significant only before correction, *F*(3, 46.44) = 3.27, *p* = .029, *p*_BH_ = .146, ω² = .008. The remaining omnibus tests were nonsignificant (*p*s ≥ .124, ω²s ≤ .011), as were all Kruskal–Wallis tests (*p*s ≥ .257).

In Welch’s *t* tests for the planned group pairs, NC R participants reported lower positive mood than HC users, *t*(42.31) = −3.11, *p* = .003, *p*_BH_ = .017, *g* = −0.64, 95% CI [−1.06, −0.23]. Compared with postmenopausal participants, NC R participants reported lower transcendence, a difference significant only before correction (*t*(31.19) = −2.35, *p* = .025, *p*_BH_ = .126, *g* = −0.53 [−0.98, −0.08]). Differences in total scores (*t*(27.44) = −1.81, *p* = .081, *p*_BH_ = .161, *g* = −0.43 [−0.90, 0.04]) and mysticality (*t*(31.90) = −1.71, *p* = .097, *p*_BH_ = .161, *g* = −0.38 [−0.83, 0.06]) were in the same direction and marginal only before correction. Perimenopausal participants reported lower positive mood than HC users, a marginal difference before correction (*t*(47.98) = −1.79, *p* = .080, *p*_BH_ = .399, *g* = −0.47 [−0.98, 0.05]). No other mean differences approached significance (*p*s ≥ .183, |*g*|s ≤ 0.33).

All Mann–Whitney *U* tests for the planned pairs were nonsignificant (smallest *p* = .079 for positive mood, NC R vs. HC). Means did not differ significantly for NC IR versus perimenopausal participants (*p*s ≥ .286, |*g*|s ≤ 0.28) or NC IR versus NC R participants (*p*s ≥ .544, |*g*|s ≤ 0.14). Both exploratory comparisons were also nonsignificant in Mann–Whitney *U* tests (*p*s ≥ .451 and *p*s ≥ .242, respectively).

### MC Phase (Question 2)

Figure 3 shows group sizes by phase and coding scheme.

**Figure 3.**
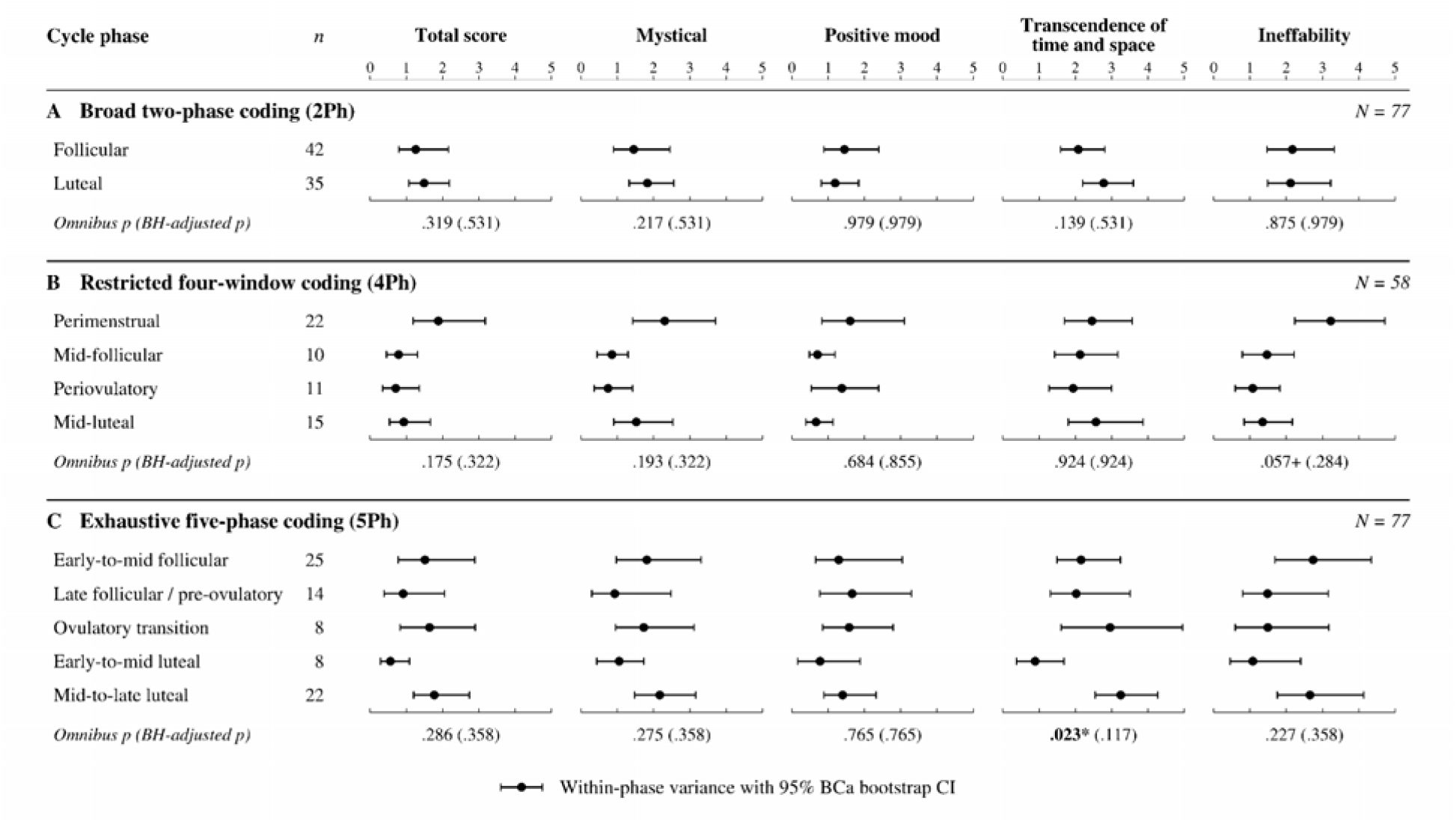
Within-Group Variances of MEQ-30 Scores by MC Phase and Coding Schemes. *Note. Points show within-phase variances with 95% bias-corrected and accelerated (BCa) bootstrap confidence intervals. Parentheses give Brown–Forsythe p values after Benjamini–Hochberg (BH) correction across five outcomes per scheme. * p < .05 before correction only. + .05* ≤ *unadjusted p < .10*.

#### Broad two-phase coding (2Ph)

In nondirectional Brown–Forsythe tests (Figure 3A), follicular and luteal variances did not differ significantly for transcendence (*F*(1, 75) = 2.23, *p* = .139, *p*_BH_ = .531, ω² = .016, luteal variance = 2.78, follicular variance = 2.08), mysticality (*F*(1, 75) = 1.55, *p* = .217, *p*_BH_ = .531, ω² = .007),the total score (*F*(1, 75) = 1.01, *p* = .319, *p*_BH_ = .531, ω² < .001), positive mood, or ineffability (both *F*s < 1).

#### Restricted four-window coding (4Ph)

Ineffability variance differed marginally across windows only before correction (Figure 3B), *F*(3, 54) = 2.67, *p* = .057, *p*_BH_ = .284, ω² = .079. The perimenstrual window had the largest variance (3.22). Variance differences were nonsignificant for the total score (*F*(3, 54) = 1.72, *p* = .175, *p*_BH_ = .322, ω² = .036), mysticality (*F*(3, 54) = 1.63, *p* = .193, *p*_BH_ = .322, ω² = .032), positive mood, and transcendence (both *F*s < 1).

#### Exhaustive five-phase coding (5Ph)

Transcendence variance differed significantly across phases only before correction (Figure 3C), *F*(4, 72) = 3.01, *p* = .023, *p*_BH_ = .117, ω² = .095. Variance ranged from 0.89 (early-to-mid luteal phase) to 3.25 (mid-to-late luteal phase). Differences were nonsignificant for the total score (*F*(4, 72) = 1.28, *p* = .286, *p*_BH_ = .358, ω² = .014), mysticality (*F*(4, 72) = 1.31, *p* = .275, *p*_BH_ = .358, ω² = .016), ineffability (*F*(4, 72) = 1.45, *p* = .227, *p*_BH_ = .358, ω² = .023), and positive mood (*F* < 1).

#### Mean differences

Nondirectional Welch’s ANOVAs found no significant phase differences in mean MEQ-30 scores under follicular/luteal (*p*s ≥ .139, ω²s ≤ .016), four-window (*p*s ≥ .446, ω²s ≤ .009), or five-phase coding (*p*s ≥ .297, all ω²s = 0). Kruskal–Wallis tests were also nonsignificant under 2Ph (*p*s ≥ .119), 4Ph (*p*s ≥ .649), and 5Ph (*p*s ≥ .471). Figures S2 to S4 show score distributions by phase for each scheme.

#### Comparison across coding schemes

Variability effect sizes were descriptively larger than under 2Ph in both finer schemes for three of five outcomes and under 5Ph for transcendence, whereas mean effect sizes remained near zero (Figure S7). Variance peaked in the perimenstrual window for four of five outcomes under 4Ph and in the mid-to-late luteal phase for three of five under 5Ph (Figure 3B and 3C).

## General Discussion

We examined between-participant differences in mystical-type psychedelic experiences across self-reported reproductive groups. We hypothesised reproductive status would be associated with outcome variability and means, with greater variability accompanying greater hormonal fluctuation. Consistent with this hypothesis, NC R participants showed greater within-group variability than postmenopausal participants in transcendence of time and space (the only outcome whose variability differed across the four groups) and, marginally, in mysticality. NC R participants were descriptively more variable than HC users across all five outcomes. Differences in positive mood and transcendence of time and space were significant before correction but marginal afterwards. NC R participants reported lower mean positive mood than HC users. Groups assumed to share aspects of endogenous ovarian cyclicity did not differ significantly (NC R versus perimenopausal participants and HC users versus postmenopausal participants). No differences associated with MC phase or irregular cycles survived correction, and some involving perimenopausal participants or cycle phase were significant only before correction. Given the exploratory design and retrospective, self-reported naturalistic data, these findings remain preliminary.

### Reproductive Groups (Question 1)

We observed greater variability in NC R participants than HC users on all MEQ-30 outcomes. For positive mood and transcendence of time and space, differences were significant before correction and marginal afterwards. This is consistent with hormonal fluctuation contributing to variability in mystical-type psychedelic experiences. NC R experiences spanned menstrual phases and thereby different endocrine states, whereas HC use can reduce or suppress endogenous hormone cyclicity (Casto et al., 2022; D’Arpe et al., 2016; Teal & Edelman, 2021). However, endogenous hormonal fluctuation was unmeasured, and HC users are endocrinologically heterogeneous. This difference therefore cannot be attributed specifically to suppressed endogenous cyclicity or a specific endocrine state.

One possible mechanism is that ovarian hormones modulate 5-HT2A receptor binding (Kugaya et al., 2003; Moses et al., 2000). Cycle-related fluctuations could produce between-person differences in receptor state during psychedelic use, whereas the presumed endocrine stability of HC use could yield more uniform receptor function and experiences. Preliminary PET evidence indicates lower 5-HT2A binding in its high-affinity state among combined oral contraceptive users (Kauffmann et al., 2025, preprint), and preclinical evidence suggests that behavioural responses to psilocybin vary across the oestrous cycle (Zylko et al., 2025). How receptor state influences subjective psychedelic intensity and variability requires further investigation.

The clearest dispersion finding concerned transcendence of time and space, the only outcome with an omnibus group variability difference. NC R participants were more variable than postmenopausal participants after correction, and than HC users before correction. This dimension captures timelessness and limitless space (Barrett et al., 2015; MacLean et al., 2012). Temporal experience has been linked to interoception and self-processing (Craig, 2009; Meissner & Wittmann, 2011; Wittmann, 2013, 2015), and psychedelic ego dissolution to insular and temporoparietal connectivity (Tagliazucchi et al., 2016). In a precision-imaging study, transcendence of time and space correlated most strongly with psilocybin-induced connectivity change (Siegel et al., 2024). Time perception may differ across menstrual phases, although findings are inconsistent (Farjampour & Hellström, 2000; Montgomery, 1979; Morofushi et al., 2001), and resting-state connectivity varies with menstrual phase, oral contraceptive use, and hormone levels (Petersen et al., 2014; Pritschet et al., 2020). Hormonal context might therefore influence this dimension through temporal-processing or related networks, a possibility requiring direct testing.

Perimenopausal participants were expected to show greater variability than HC users and postmenopausal participants, given their irregular endocrine fluctuations. Variance ratios were in the expected direction for all outcomes, but only greater mysticality variability relative to postmenopausal participants was significant, only before correction. This may reflect limited power and the heterogeneity of perimenopause, which spans early stages with largely preserved cyclicity and later stages with prolonged amenorrhoea and lower hormone levels.

Two pairs of groups were assumed to share aspects of endogenous ovarian cyclicity while differing in age, life stage, and exogenous hormone exposure: NC R and perimenopausal participants (hormonal fluctuation) and HC users and postmenopausal participants (relatively stable endogenous hormone levels). In both pairs, variability did not differ significantly on any outcome. For NC R and perimenopausal participants, variance ratios were close to 1 (range 0.80 to 1.26), and all confidence intervals included 1; for HC users and postmenopausal participants, confidence intervals were wider, and for positive mood the interval narrowly excluded 1 (see below). These patterns raise the possibility that ovarian hormonal heterogeneity contributes to between-participant variability in mystical-type experiences. However, non-significant differences do not establish equivalence (Altman & Bland, 1995), and differences between perimenopausal participants and the two assumed stable groups did not survive correction. Because reproductive status was self-reported and not objectively verified, the proposed pattern is indicative and requires further investigation.

HC users showed the lowest variability in positive mood, differing from NC R participants significantly before correction and marginally thereafter (pBH = .0501), with a variance-ratio confidence interval excluding 1. The postmenopausal group helps evaluate two possible explanations. If low variability reflected absent cyclic hormonal fluctuation, postmenopausal participants should show similarly low variability; if it reflected a ceiling effect, it should appear in groups with comparably high scores. Postmenopausal participants also had high mean positive mood scores, yet their variance was about four times that of HC users, although the Brown–Forsythe contrast was not significant. Low variability may thus be specific to HC use, although a ceiling effect cannot be excluded. Beyond suppressing cyclic ovarian hormone fluctuations, HC lowers ALLO (Gilfarb & Leuner, 2022), and neuroactive steroids modulate neurotransmitter systems implicated in affect regulation (Amin et al., 2006). Because pre-drug affective states predict psychedelic response (Vizeli et al., 2024), this could produce a more uniform affective set and, in turn, more uniform emotional experiences. Age and life stage may also contribute. The higher mean positive mood among HC users relative to NC R participants was also the only mean difference to survive multiple-comparison correction. Together with their lower variability, this raises the possibility that HC use may be associated with more consistently positive affective experiences. Given the non-significant rank-based sensitivity analysis and the absence of pre-drug affect and hormonal assessments, these interpretations remain tentative.

Neither dispersion nor mean scores of NC IR participants differed significantly from those of perimenopausal or NC R participants. Wide variance-ratio confidence intervals preclude establishing similarity or equivalence (Altman & Bland, 1995), or determining which reference group NC IR participants more closely resemble. Because individuals with irregular cycles are routinely excluded from neuroendocrine research and irregularity can reflect heterogeneous causes (Heller, Christensen, et al., 2025), future studies should characterise these causes and their hormonal profiles rather than assume a common endocrine pattern.

MEQ-30 scores, including the positive mood and transcendence of time and space subscales, have been associated with persisting positive effects, well-being, and symptom reduction across controlled, clinical, and naturalistic studies (Bostoen et al., 2026; Griffiths et al., 2016; McCulloch et al., 2022; Nayak et al., 2023; Ross et al., 2016; Sznitman et al., 2025). This heterogeneity warrants prospective examination of whether reproductive context shapes acute experiences and their relation to subsequent well-being or symptom change, distinguishing contraceptive formulations, routes, and regimens and verifying hormonal status.

### MC Phase (Question 2)

No phase comparison survived Benjamini–Hochberg correction under any coding scheme. Before correction, a dispersion difference emerged only for transcendence of time and space under 5Ph coding, with the largest variance in the mid-to-late luteal phase, preceding menses. Descriptively, variability peaked in the late luteal or perimenstrual window for most outcomes under both finer schemes.

The coding schemes were dependent partitions of the same NC R participants with different phase boundaries and sample inclusion, so participants grouped together under one scheme were often split or excluded under another. Phase definitions alone cannot therefore explain between-scheme differences. Nevertheless, dispersion effect sizes were descriptively larger under finer coding for four of five outcomes, supporting investigation of narrow, biologically-informed cycle windows rather than relying solely on a follicular-luteal distinction (Schmalenberger et al., 2021; Allen et al., 2016).

The 5Ph coding retains all participants, but some phases span hormonal transitions, whereas 4Ph coding offers more hormonally distinct windows (Schmalenberger et al., 2021) but excludes participants, reducing sample size and potentially introducing selection bias. Coding scheme selection should reflect study aims and constraints.

The late luteal and perimenstrual window, where variability tended to peak, coincides with declining P4 and ALLO (e.g., Hamidovic et al., 2023) and premenstrual or perimenstrual exacerbation of affective, anxiety-related, and other symptoms in some individuals (Eisenlohr-Moul, 2025; Kuehner & Nayman, 2021). Because such exacerbation is concentrated in hormone-sensitive individuals, this window could increase the spread of experiences without shifting the mean, consistent with variability but not mean differences. Self-reported PMDD in this subsample (19.5%) exceeded pooled estimates for prospectively confirmed (3.2%) and provisional (7.7%) diagnoses (Reilly et al., 2024). Because these conditions were self-reported and their phase distribution was unexamined, they provide context rather than explanation.

The pattern for transcendence of time and space, which also differed between NC R and postmenopausal participants, suggests that psychedelic temporal and spatial experiences may vary with hormonal state. One study reported longer time production in the late luteal phase in healthy women (Morofushi et al., 2001), although without hormone measurements. This may also have clinical relevance: pre-drug affective states predict psychedelic response (Vizeli et al., 2024), and mystical-type experiences have been associated with subsequent well-being and symptom change (Griffiths et al., 2008; Ko et al., 2022). Future studies could examine whether greater variability in acute experiences during the late luteal window relates to subsequent beneficial or adverse mental state changes, particularly among individuals with premenstrual symptom worsening. This remains speculative because the phase difference did not survive correction, post-experience mental health was not assessed, and causality between mystical-type experiences and therapeutic outcomes is not established; the late luteal and perimenstrual window therefore warrants targeted prospective investigation.

The greater variability of NC R than HC participants was hypothesised to reflect experiences at different cycle phases. The absence of robust phase effects does not directly support this account, but small, narrow-window or hormone-sensitivity effects could still increase NC R variability while remaining non-detectable across broadly defined phases. Timing of use in a naturalistic sample may also relate to symptom burden and motivations: a survey of substance use to manage premenstrual symptoms reported more frequent psychedelic use in the luteal than follicular phase (Nazareth et al., 2026).

Prospective studies, including the open-label low-dose psilocybin study protocol (Kothiwala et al., 2026), are needed to distinguish these possibilities. Testing whether finer phase resolution captures meaningful differences requires independent samples with pre-specified phase definitions and biological verification of ovulation, such as basal body temperature tracking or urinary luteinising hormone tests. These should ideally be complemented by hormone measurements for continuous analyses without arbitrary phase boundaries in within-person designs across cycle phases (Allen et al., 2016; Schmalenberger et al., 2021), alongside assessment of pre-drug affect, symptom burden, motivations, and setting.

## Limitations

Several limitations should be considered. First, this retrospective online survey captured one self-reported experience per participant, precluding separation of within-person cycle-related variability from between-person differences. R**e**productive status and HC use were assessed at survey completion, whereas MC timing referred retrospectively to the psychedelic experience. MEQ-30 scores concerned the latest psychedelic experience, with variable recall intervals, risking recall error. Hormonal and ovulation verification, standardised menopausal staging, and differentiation by contraceptive type were lacking. Second, substance, dose, set, and setting were not controlled. These factors contribute to variability in mystical-type experiences (Viljoen et al., 2026), and between-group differences in these factors could influence variability independently of hormonal state. Third, small groups limited power and widened confidence intervals; the smallest groups’ estimates and bootstrap intervals may be unstable. Fourth, multiple-comparison correction controls each analysis’s false discovery rate, and results significant only before correction remain hypothesis-generating. Fifth, bounded MEQ-30 scores may restrict variability through ceiling effects. Finally, online self-selection may limit generalisability to clinical populations and therapeutic settings.

## Methods

### Study design and participants

The Survey of Female Psychedelic Use (Lockwood et al., in preparation) was developed by Hystelica (www.hystelica.com). The present study used a combined dataset of 226 participant records drawn from three survey datasets (n=169, 46, and 11) before applying the analysis-specific exclusion below. Participant flow is shown in Figure 4. King’s College London granted ethical approval (HR-22/23-36797). All procedures followed relevant guidelines and regulations and the Declaration of Helsinki. The survey targeted adults (≥18 years) assigned female at birth who had experienced at least one full MC and previously used a classic psychedelic at a hallucinogenic dose. Inclusion criteria were: Born female, ≥ 18 years, ≥ 1 full MC, and sufficient English comprehension. Exclusion criteria included: < 18 years, biologically male, hysterectomy, current hormone-blocking therapy, or insufficient English. Psychedelic drug type and dose level were not reported or analysed. This report was prepared in accordance with the STROBE Statement for cross-sectional studies. The completed checklist is provided in the Supporting Information (Table S1). To reduce selection bias, recruitment (June 2023–July 2025) used several online channels including Instagram, Facebook, online community groups, conference advertisements, and the Hystelica website. All participants provided informed consent electronically after reading an online information sheet, then completed the survey remotely via SurveyMonkey, and were entered into a prize draw upon completion. Most participants were aged 25–35 (n = 66) or 36–45 years (n = 54). Table 2 details the age distribution and other sample characteristics. No formal sample-size calculation was conducted for the present analysis.

**Figure 4.**
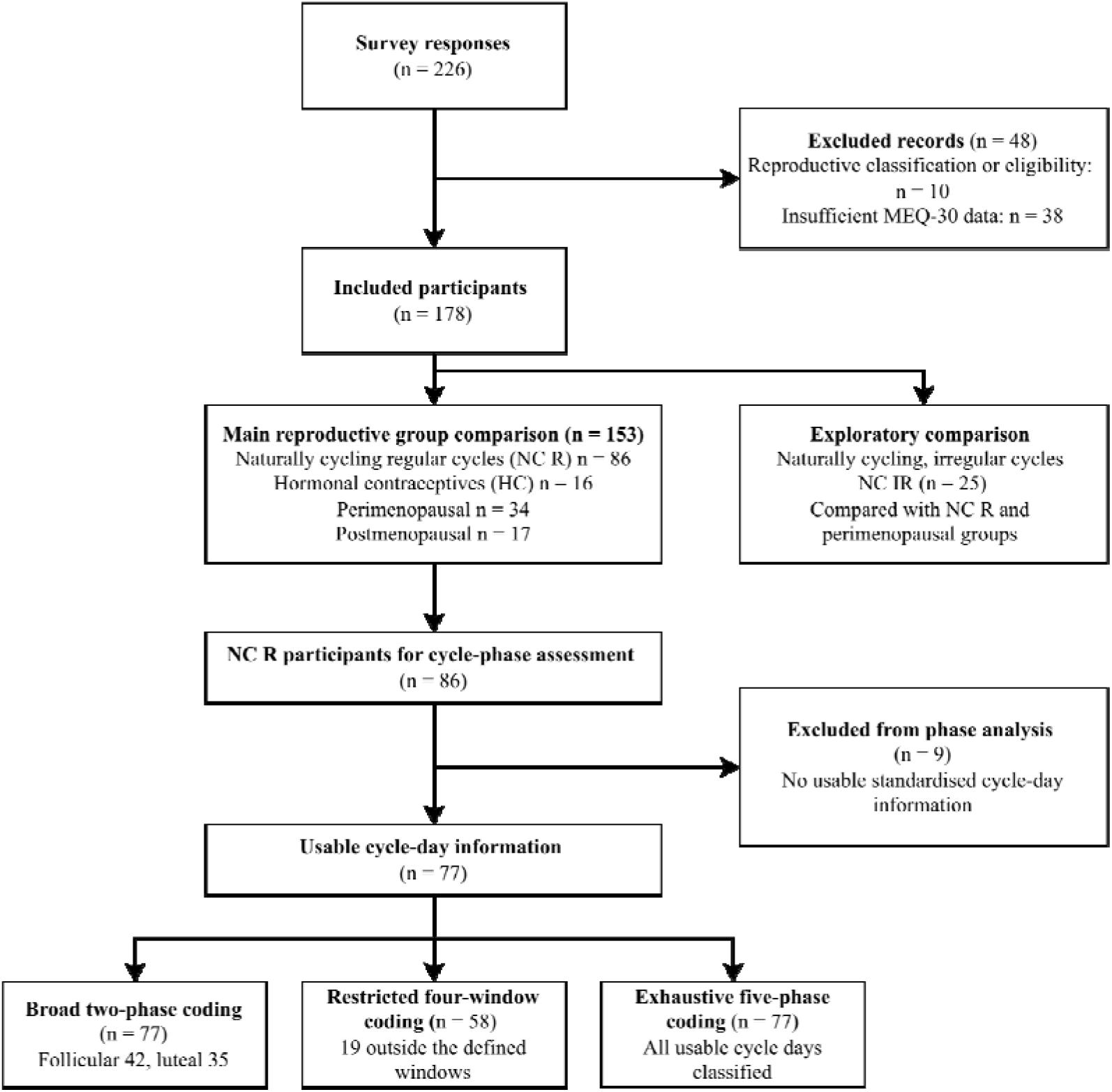
Participant flowchart. Note. NC R and NC IR denote naturally cycling participants with regular and irregular cycles, respectively. HC = hormonal contraception. MEQ-30 = 30-item Mystical Experience Questionnaire. The three phase-coding schemes use overlapping, nonindependent samples. Across reproductive groups, missing item responses yielded n = 177 (MEQ-30 total score, mysticality, and transcendence of time and space) and n = 178 (positive mood and ineffability).

**Table 2.** Demographics.

| **Characteristic** | **Overall N = 178** | **NC R n = 86** | **NC IR n = 25** | **HC n = 16** | **PeriM n = 34** | **PostM n = 17** |
|---|---|---|---|---|---|---|
| ***Age n (%)*** |  |  |  |  |  |  |
| 18–24 | 12 (6.7) | 5 (5.8) | 4 (16.0) | 3 (18.8) | 0 | 0 |
| 25–35 | 66 (37.1) | 42 (48.8) | 15 (60.0) | 8 (50.0) | 1 (2.9) | 0 |
| 36–45 | 54 (30.3) | 33 (38.4) | 5 (20.0) | 5 (31.3) | 11 (32.4) | 0 |
| 46–55 | 35 (19.7) | 5 (5.8) | 1 (4.0) | 0 | 22 (64.7) | 7 (41.2) |
| 56–65 | 8 (4.5) | 0 | 0 | 0 | 0 | 8 (47.1) |
| 66–75 | 2 (1.1) | 0 | 0 | 0 | 0 | 2 (11.8) |
| Missing information | 1 (0.6) | 1 (1.2) | 0 | 0 | 0 | 0 |
| ***Gender response*** |  |  |  |  |  |  |
| Identifies with gender assigned at birth | 138 | 70 | 20 | 13 | 27 | 8 |
| Woman | 29 | 11 | 4 | 2 | 6 | 6 |
| Fluid | 3 | 2 | 0 | 0 | 1 | 0 |
| Missing | 8 | 3 | 1 | 1 | 0 | 3 |
| ***Diagnosis/condition*** |  |  |  |  |  |  |
| Depressive disorder | 27 | 10 | 2 | 0 | 10 | 5 |
| Anxiety disorder | 27 | 16 | 3 | 3 | 2 | 3 |
| PMDD | 24 | 15 | 6 | 2 | 1 | 0 |
| Autoimmune disorder | 11 | 7 | 0 | 1 | 2 | 1 |
| Dysmenorrhea | 10 | 7 | 0 | 0 | 1 | 2 |
| PMS | 7 | 3 | 2 | 1 | 1 | 0 |
| Amenorrhoea | 4 | 2 | 1 | 1 | 0 | 0 |
| Endometriosis | 4 | 3 | 0 | 0 | 0 | 1 |
| Fibromyalgia | 2 | 0 | 0 | 0 | 1 | 1 |
| Menorrhagia | 2 | 1 | 0 | 0 | 0 | 1 |
| Metrorrhagia | 1 | 0 | 1 | 0 | 0 | 0 |
| Other selected condition | 21 | 7 | 5 | 0 | 4 | 5 |

*Note: Age is represented as n(%); gender and diagnosis/condition values are counts (n). Percentages use the total sample size of each column. Age was recorded in bands. Diagnosis/condition counts show self-reported responses. PMS = premenstrual syndrome; PMDD = premenstrual dysphoric disorder*

Ten records were excluded because reproductive status and cycle regularity were unclassifiable, inconsistent, or incompatible with group criteria. Thirty-eight were excluded because the MEQ-30 data were absent or insufficient to calculate any subscale using an 80% completion criterion. The final dataset included 178 participants: 86 NC with regular cycles (NC R), 25 NC with irregular cycles (NC IR), 16 HC users, 34 perimenopausal participants, and 17 postmenopausal participants. Only 77 of 86 NC R participants provided sufficient data for cycle phase analysis (see Figure 4); of these, 15 (19.5%) self-reported PMDD and two (2.6%) PMS.

### Measures

1. **Reproductive context**: Reproductive context was characterised using self-reported reproductive status, HC use, and retrospectively assessed MC regularity at Survey completion. MC phase at the time of the psychedelic experience was assessed separately. Participants reporting no HC use were classified as NC R if they reported regular MCs of 21–35 days with ≤7 day variability, or as NC IR if they reported irregular cycles or self-reported cycle duration or variability fell outside these criteria. Participants reporting use of the combined pill, progestogen-only pill, contraceptive implant, contraceptive injection, contraceptive patch, intrauterine system, or vaginal ring were classified as HC users. Given the modest sample size, HC users were analysed as a single group, without differentiation by hormonal contraceptive type. Participants were classified as perimenopausal or postmenopausal according to their self-reported reproductive status.
2. **MC timing and phase classification**: For NC R participants, we standardised the reported or reconstructed cycle day of the psychedelic experience to a 28-day cycle (sMCday). We proportionally rescaled follicular days and counted luteal days back from the next expected menses, assuming a 14-day luteal phase (R code in Blest-Hopley et al., 2026; in preparation). Figure 1 (lower panel) shows the broad two-phase (2Ph), restricted four-window (4Ph, adapted from Schmalenberger et al., 2021), and exhaustive five-phase (5Ph, also informed by Gloe et al., 2023) classifications.
3. **Mystical-type psychedelic experiences**: The 30-item Mystical Experience Questionnaire (MEQ-30; Barrett et al., 2015; MacLean et al., 2012) assessed self-reported mystical-type experiences in the participants’ most recent psychedelic experience. Items are rated from 0 (none) to 5 (extreme). Mean outcomes included the total score and four subscales: mysticality (15 items), positive mood (6), transcendence of time and space (6), and ineffability (3). Subscale inclusion required ≥80% item completion (12/15, 5/6, 5/6, and 3/3, respectively). Missing subscale scores precluded only corresponding subscale and total-score analyses. Total scores required four scorable subscales, each weighted by item count. Sample sizes were n = 177 for total, mysticality, and transcendence of time and space scores, and n = 178 for positive mood and ineffability. Internal consistency was excellent (Cronbach’s α = .97 overall; .96, .93, .93, and .94 across respective subscales).

### Data analysis

We used R 4.1.2 (R Core Team, 2021) in RStudio 2026.09.0+174. For the MEQ-30 total and four subscale scores, we calculated means, standard deviations, variances and medians by reproductive group and, within NC R, by MC phase. Given the small, unequal group sizes and bounded scores, we compared variances using the Brown–Forsythe (median-centred Levene) test, which is relatively robust to non-normality. Consistent with our hypotheses, we compared means without assuming equal variances.

#### Reproductive groups (Question 1)

We compared variability across the NC R, HC, perimenopausal, and postmenopausal groups using a non-directional omnibus Brown–Forsythe test. Regardless of the omnibus result, we tested only the six planned pairwise contrasts among these four groups. Four one-sided Brown–Forsythe contrasts tested for greater variability in the first group of each pair (NC R vs. HC, NC R vs. postmenopausal, perimenopausal vs. HC, and perimenopausal vs. postmenopausal). Because the F test is non-directional, one-sided p values came from the equivalent t test of mean absolute deviations from group medians (t² = F). We used two-sided Brown–Forsythe tests for the remaining planned contrasts (postmenopausal vs. HC and NC R vs. perimenopausal) and both exploratory contrasts (NC IR vs. perimenopausal and NC IR vs. NC R). For all contrasts, we reported variance ratios with 95% confidence intervals (Cumming, 2014) and did not interpret non-significance as evidence of similarity (Altman & Bland, 1995).

#### MC phase (Question 2)

Within NC R, we compared variability across phases using non-directional omnibus Brown–Forsythe tests, with separate multiple-comparison correction for each of the three coding schemes. We neither planned nor conducted pairwise comparisons because we had no phase-specific predictions. Because the schemes share cycle-day data, we did not formally test between-scheme differences or treat consistent findings as independent confirmations. To assess whether finer classifications were more sensitive to phase-related variation, we descriptively compared effect sizes for variance and mean differences across schemes.

### Mean differences

All exploratory mean comparisons were non-directional. For planned and exploratory pairwise contrasts, we used Welch’s t test with a Mann–Whitney U sensitivity check. For omnibus group and phase comparisons, we used Welch’s ANOVA with a Kruskal–Wallis sensitivity check. These rank-based checks assess whether scores tend to be higher in some groups, with identical distributions as the null hypothesis. Because dispersion differences alone can yield significance, we interpreted these checks separately from Welch’s tests of equal means (Fay & Proschan, 2010).

### Multiple comparisons and effect sizes

We applied the Benjamini–Hochberg false discovery rate correction across the five MEQ-30 outcomes within each omnibus test and each planned or exploratory contrast, separately for variance and mean tests. We distinguished unadjusted from adjusted p values, using “marginal” descriptively for .05 ≤ p < .10 (Altman & Krzywinski, 2024). We calculated omnibus omega-squared (ω²) from absolute deviations from group medians for variance tests and from the standard one-way ANOVA decomposition for mean tests. For pairwise mean differences, we calculated Hedges’ g with a small-sample correction and a normal-approximation confidence interval, standardising by the square root of the average of the two group variances. We reported negative ω² estimates (F < 1) as zero in the text. Figure S7 shows the original ω² estimates for the phase analyses. We reported variance-ratio confidence intervals following guidance from the American Psychological Association (2020) and Wilkinson and the Task Force on Statistical Inference (1999). We calculated these intervals using a bias-corrected and accelerated (BCa) bootstrap with 10,000 replicates, resampling separately within each group (Efron & Tibshirani, 1994). Like the Brown–Forsythe test, the bootstrap does not assume normality. We adjusted only p values. Because Brown–Forsythe tests compare mean absolute deviations from group medians and directional tests were one-sided, a variance-ratio interval may include 1 for a significant test or exclude 1 for a non-significant test.

## Conclusions

This retrospective study provides initial evidence that mystical-type psychedelic experiences differ across reproductive contexts, particularly in their variability. NC R participants showed greater variability in transcendence of time and space than postmenopausal participants, while HC users reported higher mean positive mood than NC R participants. These differences survived the specified within-family multiple-comparison correction. No MC phase comparison survived correction. Further studies, including prospective designs with verified endocrine measures, well-characterised exogenous hormone and contraceptive use and within-person assessment, should determine whether and how hormonal context contributes to mystical-type experience variability.

## Data Availability

All data produced in the present study are available upon reasonable request to the authors

## Supporting Information

The Supporting Information is available free of charge at https://pubs.acs.org/doi/[DOI to be added by ACS].

STROBE checklist for cross-sectional studies (Table S1); distributions of MEQ-30 outcomes by reproductive group (Figure S1); distributions of MEQ-30 scores by menstrual cycle phase under two-phase, four-window, and five-phase coding (Figures S2–S4); within-group variances of MEQ-30 scores in NC IR versus perimenopausal participants and in NC IR versus NC R participants (Figures S5 and S6); effect sizes for mean and variability differences across phase-coding schemes (Figure S7) (PDF)

## Author Contributions

Z.Z.C.: Conceptualization, Data curation, Formal analysis, Methodology, Resources, Supervision, Visualization, Writing – original draft, Writing – review & editing.

A.F.: Data curation, Formal analysis, Visualization, Writing – original draft, Writing – review & editing.

B.D.B.: Visualization, Writing – original draft, Writing – review & editing.

H.L.: Data curation, Validation, Writing – original draft, Writing – review & editing.

I.M.: Conceptualization, Investigation, Project administration, Writing – review & editing. L.P.: Investigation, Writing – review & editing.

G.B.-H.: Conceptualization, Investigation, Methodology, Project administration, Resources, Supervision, Writing – original draft, Writing – review & editing.All authors have read and approved the final version of the manuscript.

## Acknowledgments

The authors would like to thank all participants in the Survey of Female Psychedelic Use for sharing their experiences, as well as the community groups, organisations and anyone who supported participant recruitment and dissemination of the survey. The authors also gratefully acknowledge all those who contributed to the development and completion of this research.

## Declaration of Generative AI Use

During the preparation of this manuscript, the authors used Grammarly, Claude (Anthropic) Opus 5.5 and ChatGPT (OpenAI) Astra 6.2 to assist with language editing and condensing of the text, checking the consistency between the reported statistics and the analysis output, checking references according to APA 7th edition, and writing and revising R code for the analyses and figures. After using each tool, the authors verified all outputs, reviewed and edited the content as needed, and took full responsibility for the content of the publication.

## For Table of Contents Only

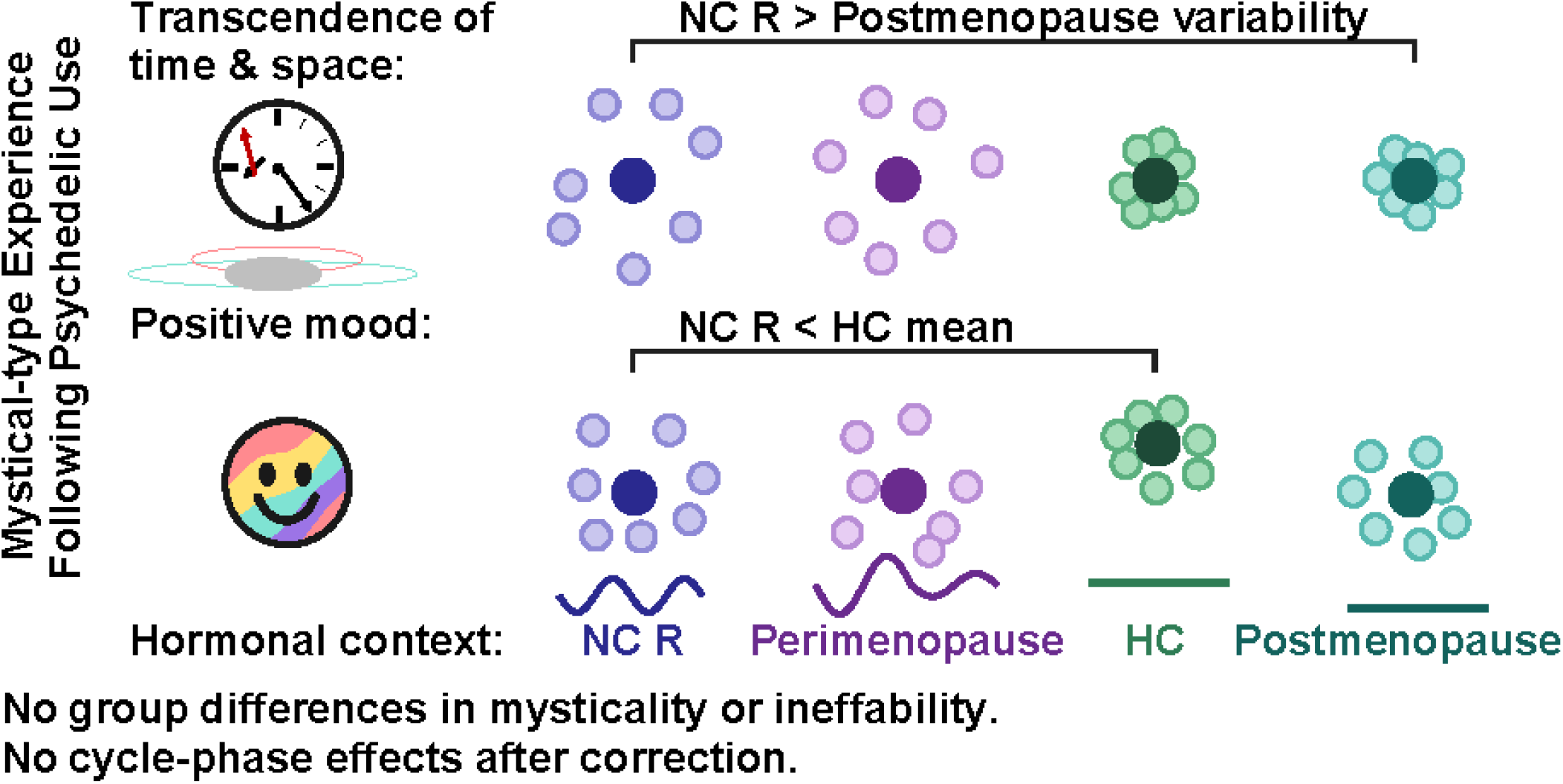

