## supplementary material for "Mapping Mystical-Type Psychedelic Experiences Across Female Reproductive Contexts and Menstrual Cycle Phases"

Zahira Z. Cohen: [drzahiracohen@gmail.com](mailto:drzahiracohen@gmail.com)

#### Contents

Number of pages: 11. Number of tables: 1. Number of figures: 7.

Table S1. STROBE checklist for cross-sectional studies, with manuscript page numbers: page S2–S3

Figure S1. Distributions of MEQ-30 outcomes by reproductive group: page S4

Figure S2. Distributions of MEQ-30 scores by menstrual cycle phase: follicular and luteal coding: page S5

Figure S3. Distributions of MEQ-30 scores by menstrual cycle phase: four-window coding: page S6

Figure S4. Distributions of MEQ-30 scores by menstrual cycle phase: five-phase coding: page S7

Figure S5. Within-group variances of MEQ-30 scores in NC IR and perimenopausal participants: page S8

Figure S6. Within-group variances of MEQ-30 scores in NC IR and NC R participants: page S9

Figure S7. Effect sizes (ω²) for differences in means and variability of MEQ-30 scores across menstrual cycle phases: page S10

References: page S11

| **Table S1**. STROBE Statement—Checklist of items that should be included in reports of *cross-sectional studies* | | | |
| --- | --- | --- | --- |
| **Section** | Item No. | Recommendation | Pages |
| **Title and abstract** | 1 | (*a*) Indicate the study’s design with a commonly used term in the title or the abstract | 2 (Abstract) |
|  |  | (*b*) Provide in the abstract an informative and balanced summary of what was done and what was found | 2–3 |
| Introduction | | |  |
| Background/rationale | 2 | Explain the scientific background and rationale for the investigation being reported | 4–8 |
| Objectives | 3 | State specific objectives, including any prespecified hypotheses | 8–9 |
| Methods | | |  |
| Study design | 4 | Present key elements of study design early in the paper | 27 |
| Setting | 5 | Describe the setting, locations, and relevant dates, including periods of recruitment, exposure, follow-up, and data collection | 27 |
| Participants | 6 | (*a*) Give the eligibility criteria, and the sources and methods of selection of participants | 27 |
| Variables | 7 | Clearly define all outcomes, exposures, predictors, potential confounders, and effect modifiers. Give diagnostic criteria, if applicable | 10 (Figure 1), 31–32 |
| Data sources/ measurement | 8 | For each variable of interest, give sources of data and details of methods of assessment (measurement). Describe comparability of assessment methods if there is more than one group | 27, 31–32 |
| Bias | 9 | Describe any efforts to address potential sources of bias | 27, 32–35 |
| Study size | 10 | Explain how the study size was arrived at | 28 |
| Quantitative variables | 11 | Explain how quantitative variables were handled in the analyses. If applicable, describe which groupings were chosen and why | 31–35 |
| Statistical methods | 12 | (*a*) Describe all statistical methods, including those used to control for confounding | 32–35 |
|  |  | (*b*) Describe any methods used to examine subgroups and interactions | 33 |
|  |  | (*c*) Explain how missing data were addressed | 28–29, 32 |
|  |  | (*d*) If applicable, describe analytical methods taking account of sampling strategy | N/A |
|  |  | (*e*) Describe any sensitivity analyses | 34 |
| Results | | |  |
| Participants | 13* | (a) Report numbers of individuals at each stage of study—eg numbers potentially eligible, examined for eligibility, confirmed eligible, included in the study, completing follow-up, and analysed | 27–29 (Figure 4, p. 29) |
|  |  | (b) Give reasons for non-participation at each stage | 28–29 (Figure 4) |
|  |  | (c) Consider use of a flow diagram | 29 (Figure 4) |
| Descriptive data | 14 | (a) Give characteristics of study participants (eg demographic, clinical, social) and information on exposures and potential confounders | 27–28, 30–31 (Table 2) |
|  |  | (b) Indicate number of participants with missing data for each variable of interest | 11–12 (Table 1), 29–30, 32 |
| Outcome data | 15 | Report numbers of outcome events or summary measures | 11–19 |
| Main results | 16 | (*a*) Give unadjusted estimates and, if applicable, confounder-adjusted estimates and their precision (eg, 95% confidence interval). Make clear which confounders were adjusted for and why they were included | 11–19 |
|  |  | (*b*) Report category boundaries when continuous variables were categorized | 10 (Figure 1), 30–31 |
|  |  | (*c*) If relevant, consider translating estimates of relative risk into absolute risk for a meaningful time period | N/A |
| Other analyses | 17 | Report other analyses done—eg analyses of subgroups and interactions, and sensitivity analyses | 15–19, 33–34 |
| Discussion | | |  |
| Key results | 18 | Summarise key results with reference to study objectives | 19 |
| Limitations | 19 | Discuss limitations of the study, taking into account sources of potential bias or imprecision. Discuss both direction and magnitude of any potential bias | 26–27 |
| Interpretation | 20 | Give a cautious overall interpretation of results considering objectives, limitations, multiplicity of analyses, results from similar studies, and other relevant evidence | 19–27, 35 |
| Generalisability | 21 | Discuss the generalisability (external validity) of the study results | 27 |
| Other information: Funding | 22 | Give the source of funding and the role of the funders for the present study and, if applicable, for the original study on which the present article is based | 38 |

**Figure S1.** Distributions of MEQ-30 Outcomes by Reproductive Group
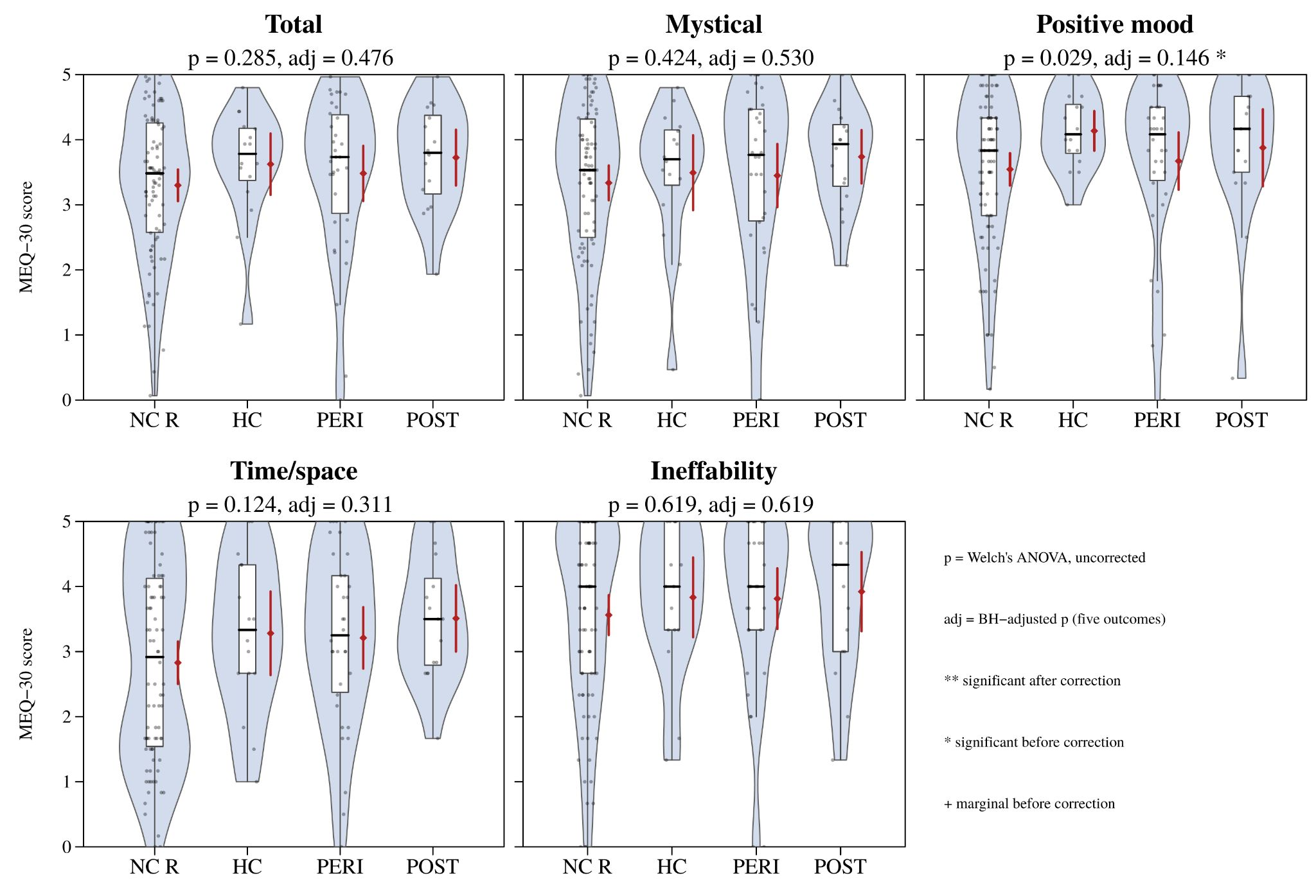

Note. Violins show the score distribution in each group. Inside each violin, the box marks the interquartile range, the horizontal line marks the median, and the whiskers extend to the most extreme values within 1.5 times the interquartile range. Grey points are individual participants, jittered horizontally. Red diamonds and bars show group means with 95% confidence intervals. The y-axis covers the full scale range (0 to 5). MEQ-30 = Mystical Experience Questionnaire-30; NC R = naturally cycling participants with regular cycles; HC = hormonal contraceptive users; PERI = perimenopausal participants; POST = postmenopausal participants. Mystical = Mysticality; Time/Space = Transcendence of time and space.

**Figure S2.** Distributions of MEQ-30 Scores by Menstrual Cycle Phase: Follicular and Luteal Coding
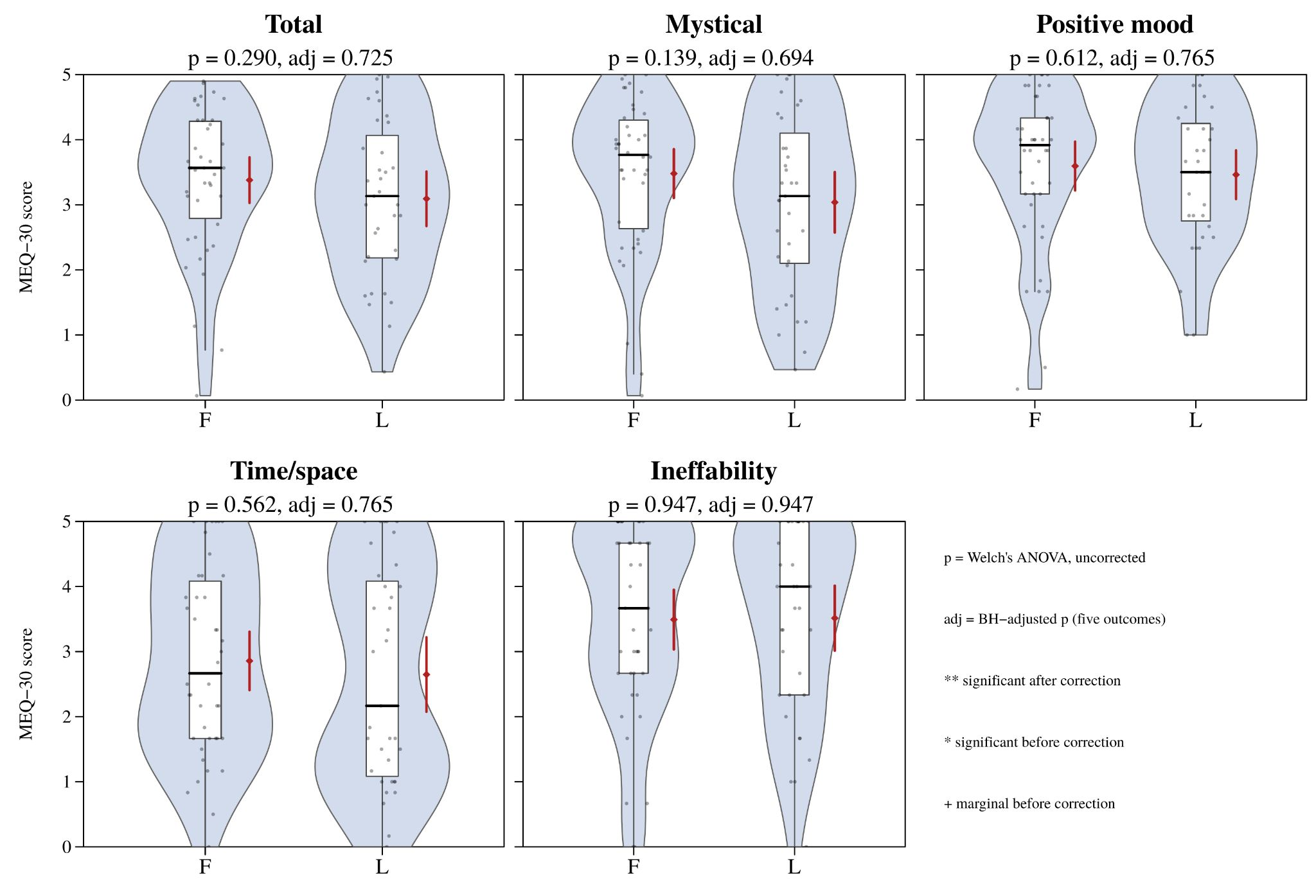

*Note.* Data are from naturally cycling participants with regular cycles (*N* = 77). Violins show the score distribution in each phase. Inside each violin, the box marks the interquartile range, the horizontal line marks the median, and the whiskers extend to the most extreme values within 1.5 times the interquartile range. Grey points are individual participants, jittered horizontally. Red diamonds and bars show phase means with 95% confidence intervals. The y-axis covers the full scale range (0 to 5). MEQ-30 = Mystical Experience Questionnaire-30; F = follicular; L = luteal. Mystical = Mysticality; Time/Space = Transcendence of time and space.

**Figure S3.** Distributions of MEQ-30 Scores by Menstrual Cycle Phase: Four-Window Coding
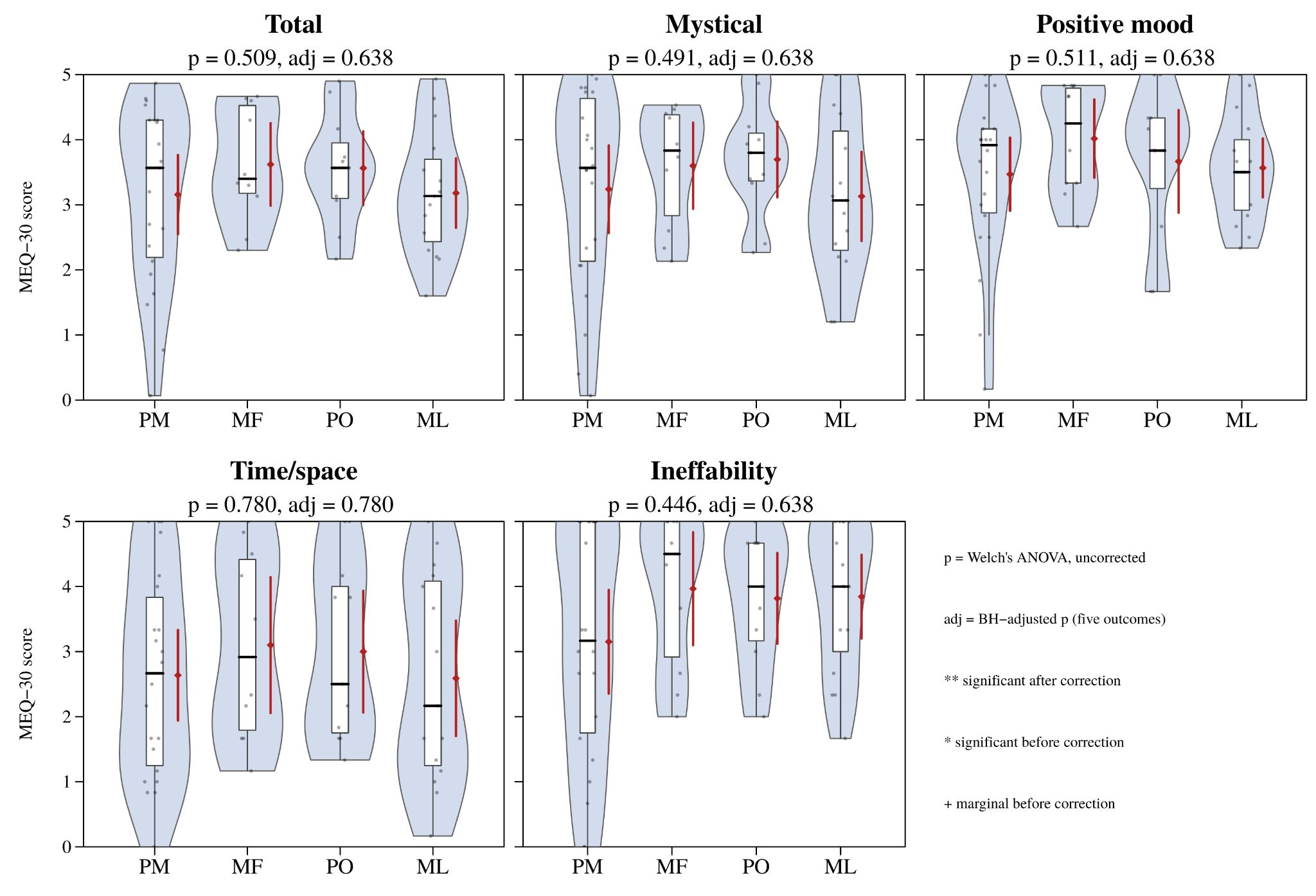

*Note.* Data are from naturally cycling participants with regular cycles whose cycle day fell within one of the four windows defined by Schmalenberger et al. (2021) (*N* = 58). This coding is part of the sensitivity analysis. Violins show the score distribution in each phase. Inside each violin, the box marks the interquartile range, the horizontal line marks the median, and the whiskers extend to the most extreme values within 1.5 times the interquartile range. Grey points are individual participants, jittered horizontally. Red diamonds and bars show phase means with 95% confidence intervals. The y-axis covers the full scale range (0 to 5). MEQ-30 = Mystical Experience Questionnaire-30; PM = perimenstrual; MF = mid-follicular; PO = periovulatory; ML = mid-luteal. Mystical = Mysticality; Time/Space = Transcendence of time and space.

**Figure S4.** Distributions of MEQ-30 Scores by Menstrual Cycle Phase: Five-Phase Coding
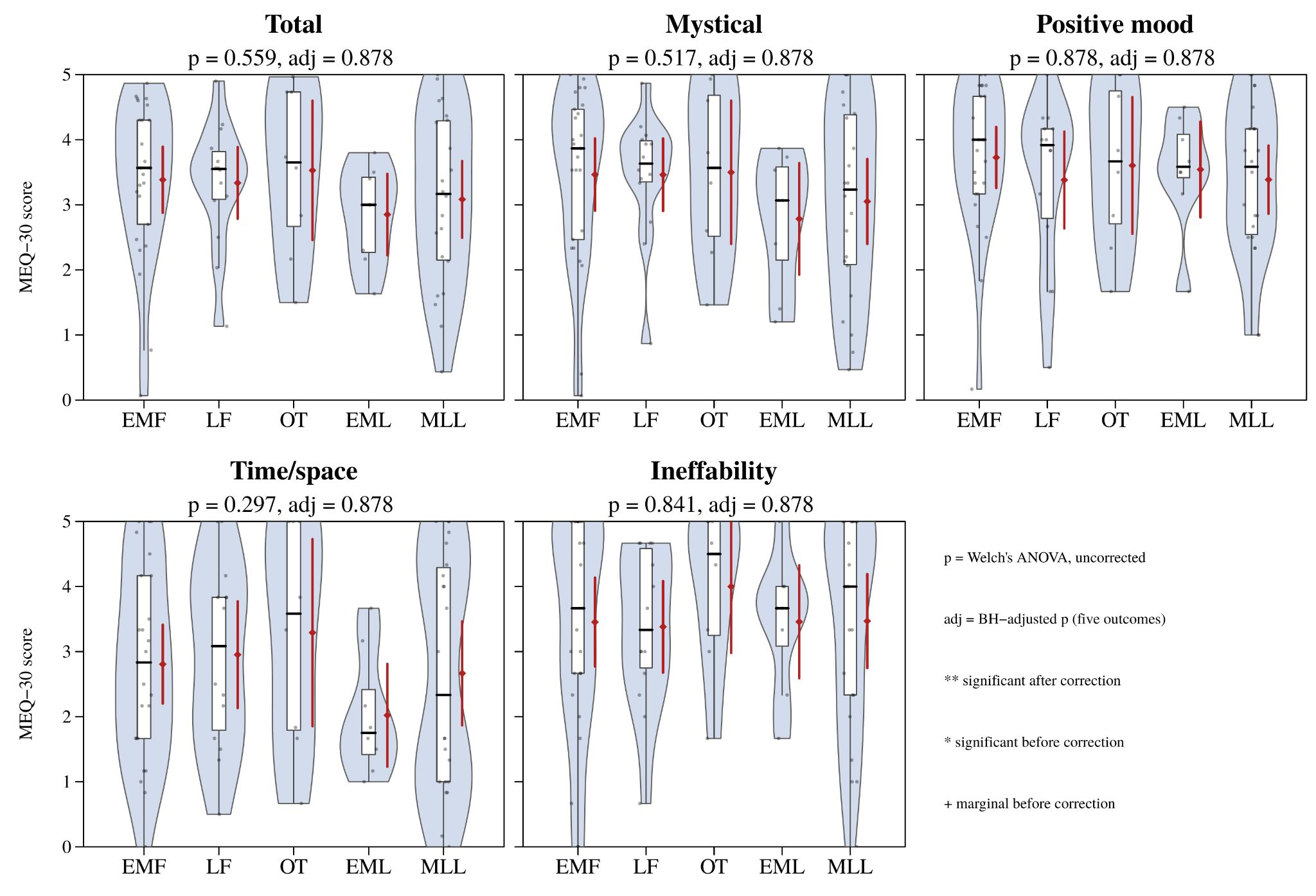

*Note.* Data are from naturally cycling participants with regular cycles (*N* = 77). This coding is part of the sensitivity analysis. Violins show the score distribution in each phase. Inside each violin, the box marks the interquartile range, the horizontal line marks the median, and the whiskers extend to the most extreme values within 1.5 times the interquartile range. Grey points are individual participants, jittered horizontally. Red diamonds and bars show phase means with 95% confidence intervals. The y-axis covers the full scale range (0 to 5). MEQ-30 = Mystical Experience Questionnaire-30; EMF = early to mid-follicular; LF = late follicular (pre-ovulatory); OT = ovulatory transition; EML = early to mid-luteal; MLL = mid to late luteal. Mystical = Mysticality; Time/Space = Transcendence of time and space.

**Figure S5.** Within-Group Variances of MEQ-30 Scores in NC IR and Perimenopausal Participants
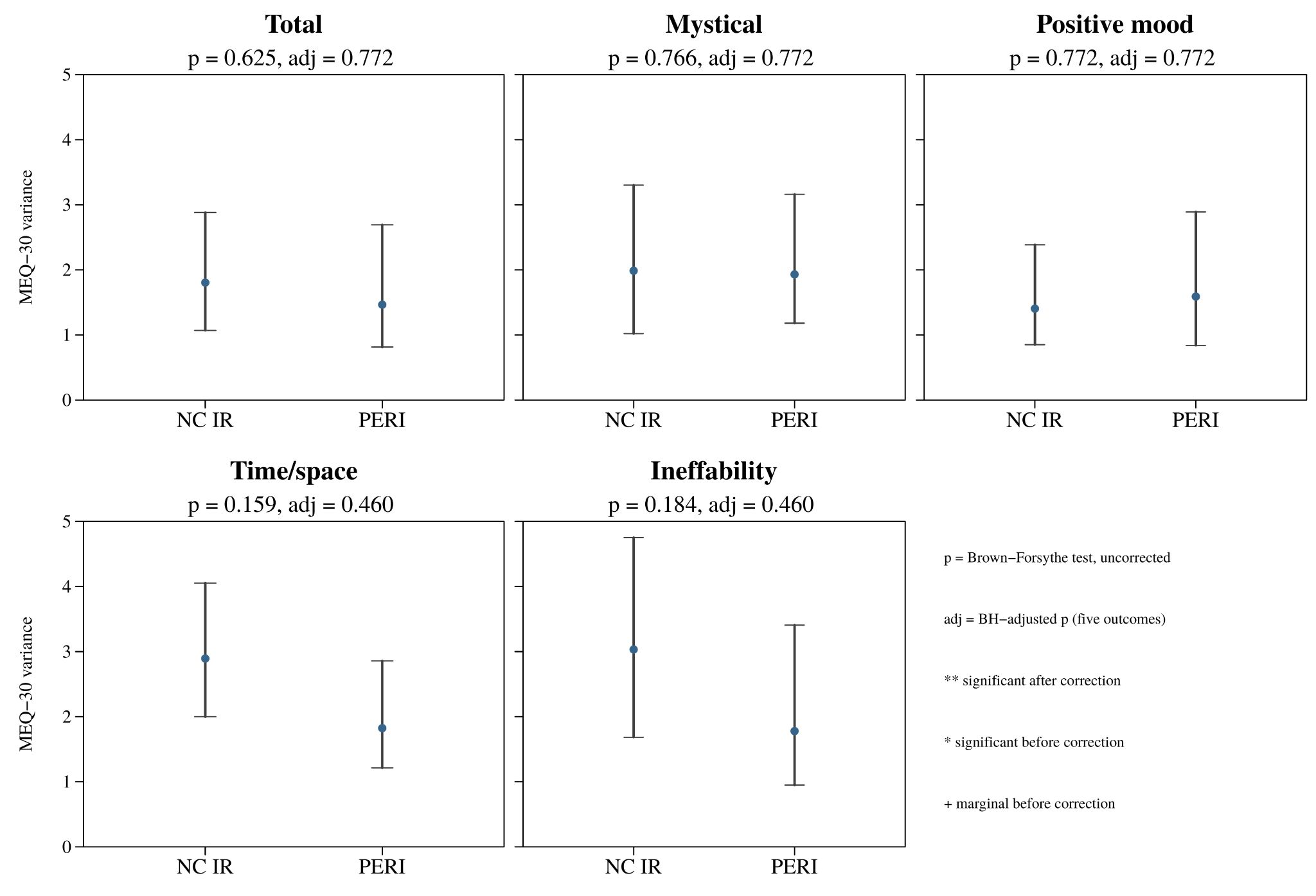

*Note.* Points show group variances and error bars show 95% BCa bootstrap confidence intervals (10,000 resamples, stratified by group). The y-axis is shared across panels and runs from 0 to 5. MEQ-30 = Mystical Experience Questionnaire-30 (scores range from 0 to 5); NC IR = naturally cycling participants with irregular cycles; PERI = perimenopausal participants. Mystical = Mysticality; Time/Space = Transcendence of time and space.

**Figure S6.** Within-Group Variances of MEQ-30 Scores in NC IR and NC R Participants
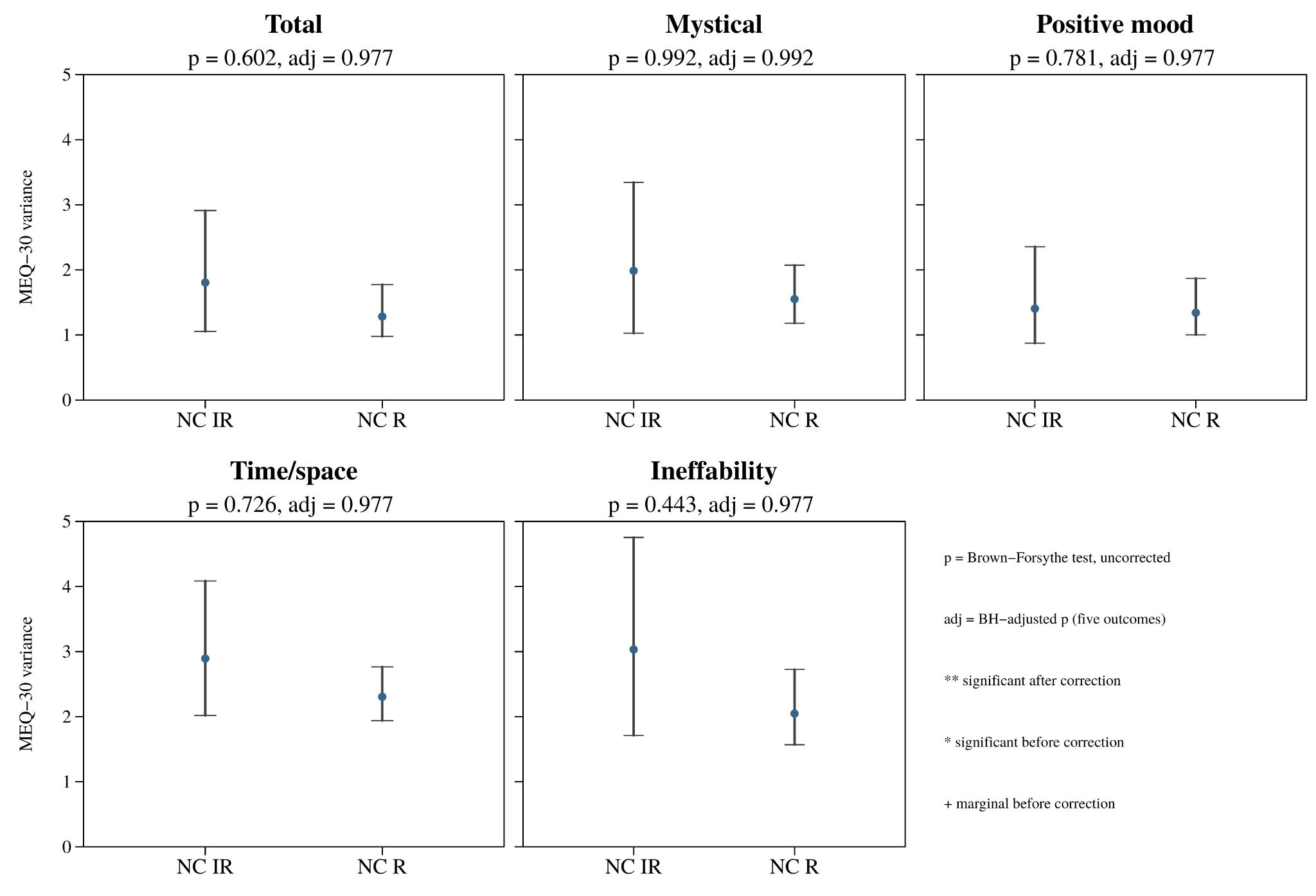

*Note.* Points show group variances and error bars show 95% BCa bootstrap confidence intervals (10,000 resamples, stratified by group). The y-axis is shared across panels and runs from 0 to 5. MEQ-30 = Mystical Experience Questionnaire-30 (scores range from 0 to 5); NC IR = naturally cycling participants with irregular cycles; NC R = naturally cycling participants with regular cycles. Mystical = Mysticality; Time/Space = Transcendence of time and space.

**Figure S7.** Effect Sizes (ω²) for Differences in Means and Variability of MEQ-30 Scores Across Menstrual Cycle Phases Under Three Phase-Coding Schemes
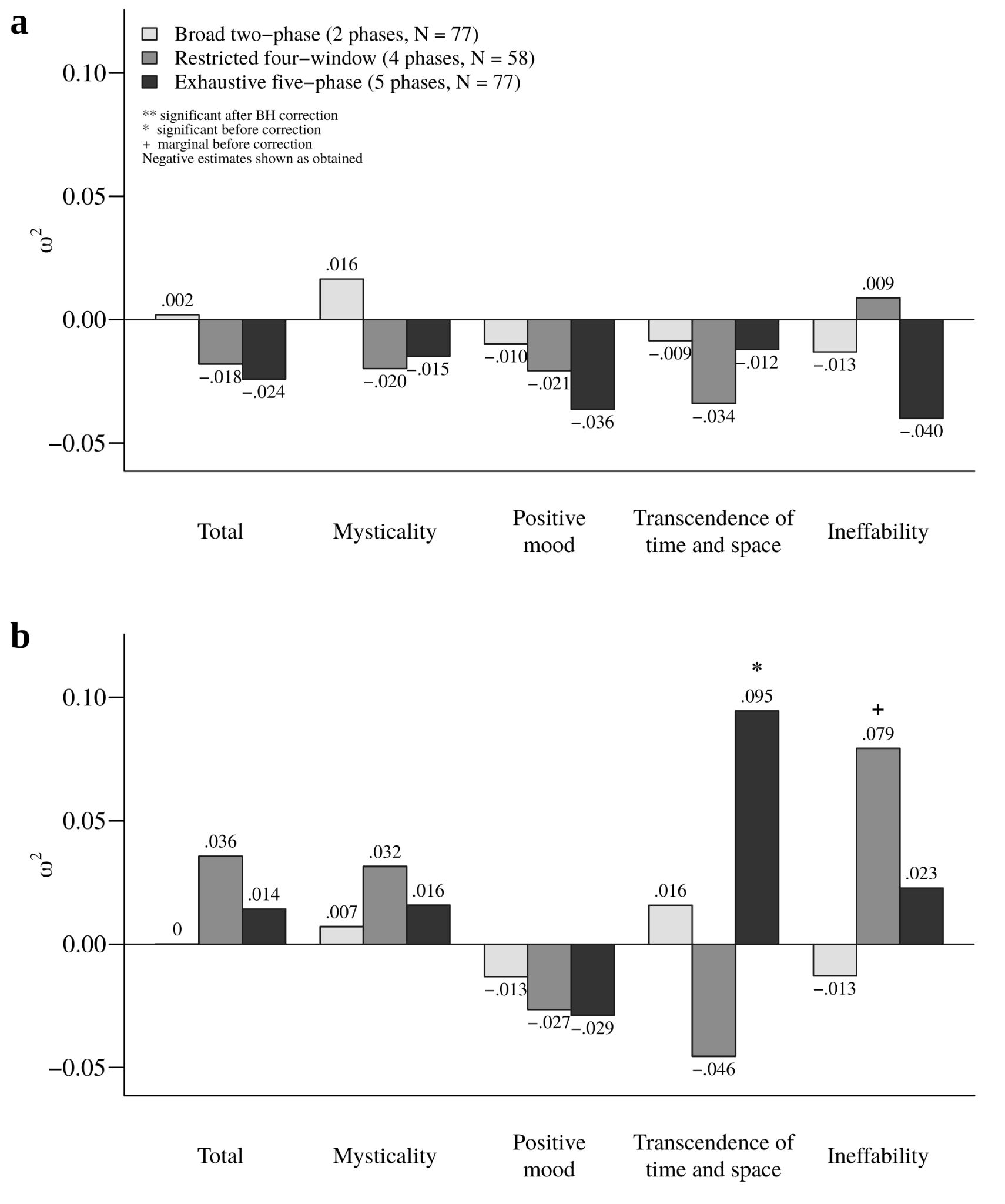

*Note.* Bars show omega-squared (ω²) from omnibus tests comparing menstrual cycle phases among naturally cycling participants with regular cycles (NC R), separately for each MEQ-30 outcome and phase-coding scheme. (a) Mean differences (Welch’s ANOVA; ω² computed from the standard one-way ANOVA decomposition). (b) Differences in variability (Brown–Forsythe test; ω² computed on absolute deviations from the phase median). Broad two-phase coding: follicular and luteal phases. Restricted four-window coding: perimenstrual, mid-follicular, periovulatory, and mid-luteal windows. Exhaustive five-phase coding: every cycle day assigned to one of five phases. Negative estimates, (F < 1), are shown as obtained and are reported as 0 in the results section text. Benjamini–Hochberg correction was applied across the five outcomes within each scheme; no effect remained significant after correction. MEQ-30 = Mystical Experience Questionnaire-30.
